# A Self-Supervised Foundation Model for Echocardiography Across Diverse Clinical Phenotypes

**DOI:** 10.64898/2026.12.21.26370654

**Authors:** Adarsha Bhattarai, Dewei Hu, D. M. Anisuzzaman, Seda Camalan, Jeffrey G. Malins, John I. Jackson, Xin Dai, Francisco Lopez-Jimenez, Paul A. Friedman, Garvan C. Kane, Zachi I. Attia

## Abstract

Echocardiography is the most common cardiovascular imaging modality and provides assessment of cardiac structure and function. However, a comprehensive echo assessment requires multiple modalities beyond two-dimensional video imaging, including color and spectral Doppler and 3D imaging. Echocardiographic artificial intelligence (AI) models are commonly developed for individual clinical targets, requiring task-specific labels and model training. We tested whether large-scale self-supervised learning could instead produce a single representation of B-mode echocardiographic video that generalizes across diverse clinical phenotypes. Starting from natural-video-pretrained weights, we continued the self-supervised training with masked autoencoding (Echo-MAE) on approximately 3.95 million B-mode echocardiographic clips from 115,876 patients. We defined 20 targets comprising 17 cardiac phenotypes and 3 patient characteristics for downstream evaluation (10 regression, 3 ordinal severity classification, and 7 binary classification tasks). With the pretrained encoder weights held fixed, we trained a lightweight prediction head for each target and evaluated performance on 101,087 held-out studies. Across eight cardiac measurements, correlations ranged from 0.734 to 0.888. Ordinal severity agreement ranged from *κ* = 0.471 to 0.697, with an area under the receiver operating characteristic curve (AUROC) of 0.914–0.947 at clinical thresholds. The foundation model performed significantly better than an end-to-end supervised multitask model on 17 of 20 targets. In zero-shot cross-site evaluation, the model generalized to external cohorts for continuous measurements and valvular disease; ejection-fraction correlation remained 0.771–0.852 across MIMIC-IV-ECHO, EchoNet-Dynamic and EchoNet-Pediatric, although calibration shifted. Together, these findings show that large-scale self-supervised learning from B-mode echocardiographic video alone can produce a foundation model for echocardiography: a shared video representation that supports diverse clinical phenotypes through lightweight task-specific supervision and transfers across datasets without site-specific retraining.

## 1. Introduction

Echocardiography is an established imaging modality for cardiovascular assessment, providing portable, non-invasive and direct visualization of cardiac structure and motion (Mitchell et al., 2019; Cardim et al., 2019; Cheitlin et al., 1997). A standard transthoracic examination contains information about ventricular size and function, chamber and valve structure, regional wall motion, valvular disease severity and intracardiac hemodynamics (Zoghbi et al., 2017; Lang et al., 2015; Nagueh et al., 2025; Baumgartner et al., 2017). These measurements and findings contribute to diagnosis, severity assessment, and therapeutic decisions. However, because of the complexity of the spatial and temporal information inherent to echocardiographic studies, interpretation requires specialized measurements and expert analysis. Furthermore, echocardiographic videos may contain substantially more information than is captured by conventional measurements and interpretation.

Artificial intelligence (AI) has expanded what can be extracted from echocardiographic images beyond conventional clinical interpretation. Early deep-learning approaches largely automated tasks already performed by clinicians, including cardiac measurements, functional assessment, and disease classification. More recent studies have demonstrated a different capability: AI can recover clinically relevant information that is not routinely apparent to human interpreters, including latent phenotypes and cardiac functional measures from inputs that would ordinarily be considered insufficient for their assessment (Ghorbani et al., 2020; Hughes et al., 2021; Anisuzzaman et al., 2026). Yet these advances have largely followed a target-first paradigm, in which a phenotype is specified in advance, labeled examples are assembled, and a model is optimized to predict that particular target. Learning directly from unlabeled echocardiographic video offers a fundamentally different approach: learning a general representation of cardiac structure and motion without specifying the clinical task. This raises a broader question: can a single task-agnostic embedding capture the diverse clinical information contained within echocardiographic videos? If so, how does the accessibility of that information depend on the pretraining domain, pretraining scale, and downstream supervision?

Supervised echocardiographic AI ranges from single-target models to multitask systems predicting quantitative and diagnostic findings (Holste et al., 2025; Anisuzzaman et al., 2026). Vision-language and self-supervised models learn echocardiographic representations using paired reports, contrastive learning, masked-video reconstruction and latent prediction (Vukadinovic et al., 2026; Munim et al., 2026; Zhang et al., 2026). Standardized benchmarks assess echo representation quality, and unified probing frameworks have been proposed for echo foundation models (Taratynova et al., 2025; Alaa et al., 2022). However, it remains unclear how broadly task-agnostic frozen video representations of B-mode echocardiography encode clinically distinct cardiac phenotypes, how phenotype accessibility depends on pretraining domain, scale and task-specific supervision, and whether readouts retain discrimination across external institutions without site-specific retraining.

Starting from natural-video-pretrained weights, we continued self-supervised training using a masked autoencoder (Echo-MAE) on approximately 4 million echocardiographic clips. Only B-mode video was used, with no Doppler input. We then held the encoder weights fixed and trained lightweight task-specific heads for 20 downstream evaluation tasks (10 continuous, 3 ordinal and 7 binary targets; Figure 1). Compared with an end-to-end supervised multitask model trained on the same downstream cohort and labels, the frozen representation performed significantly better on 17 of 20 targets and worse on one, with two differences unresolved. In controlled experiments with a fixed probing protocol, continued echocardiographic self-supervision improved performance beyond generic video pretraining. Increasing the amount of echocardiographic pretraining data produced further gains. Increasing encoder capacity yielded more modest, task-dependent changes. The amount of labeled supervision required varied across phenotypes and was greatest for uncommon findings and multi-level severity grading. Without site-specific retraining, discrimination largely transferred across three external cohorts, although calibration shifted.

**Figure 1:**
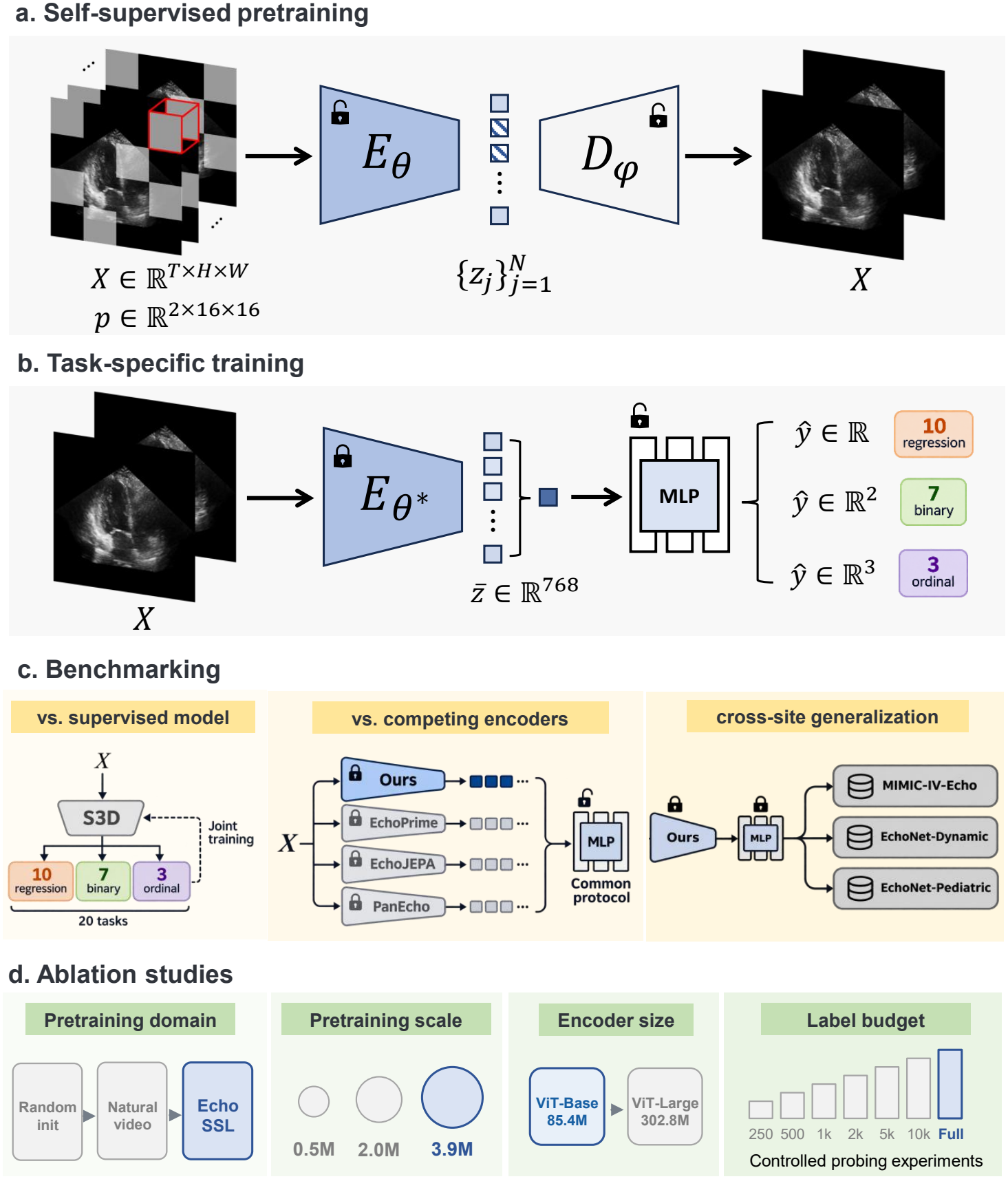
Study overview. (a) Self-supervised pretraining uses a masked autoencoder (Echo-MAE). The red cube denotes a 3D patch; blue rectangles denote patch embeddings, with shading indicating masking. (b) Lightweight task-specific multilayer perceptrons (MLPs) are trained to map mean-pooled embeddings to 20 targets. (c) Benchmarks compare Echo-MAE with a supervised multitask S3D model and three pretrained encoders. Cross-site evaluation applies our encoder and heads unchanged to three external datasets. (d) Ablations vary pretraining domain and data scale, encoder size and downstream label budget while holding other settings fixed. Blue highlights indicate the main model’s settings.

## 2. Data and Cohorts

Transthoracic echocardiographic studies were acquired at Mayo Clinic campuses in Rochester, Minnesota; Jacksonville, Florida; and Arizona, and at community practices of the Mayo Clinic Health System, between April 2000 and January 2026. The study was approved by the Mayo Clinic Institutional Review Board. The self-supervised pretraining used 3.95M clips from 115.9K patients (M, million; K, thousand). Frozen-feature probes were trained on 1.34M clips from 70.6K patients and tuned on 0.45M clips from 23.7K patients. The performance reported is on a separate cohort of 1.78M clips from 101.1K patients, one study per patient (Table 1). The pretraining, probe-training, probe-tuning, and test cohorts were mutually patient-disjoint (Figure 2).

**Table 1:** Characteristics of the study cohorts. Participants self-reported their sex, race, and ethnicity, and these data were also obtained from medical records. Cohort characteristics are summarized from the available clinical metadata before task-specific label gating. Downstream task labels were restricted to the plausible ranges defined in Methods, including age 18–120 years and LVEF 5–99%. Comorbidities are derived from institutional ICD-9 and ICD-10 diagnosis history. Charlson and Elixhauser conditions use the Quan algorithms (Quan et al., 2005) applied to codes dated strictly before the study. Atrial fibrillation and hyperlipidaemia are not categories in either index and are taken from an institutional ICD-9 and ICD-10 code mapping applied to all history up to 10 days after the study. The pretraining column describes training data only; a separate patient-level holdout of 11,504 patients was used for checkpoint selection (Appendix A.5.4).

| Characteristic | SSL pretraining | Probe training | Probe validation | Internal test |
|---|---|---|---|---|
| Clips (n) | 3,948,692 | 1,341,518 | 451,832 | 1,779,556 |
| Studies (n) | 115,876 | 70,565 | 23,702 | 101,087 |
| Patients (n) | 115,876 | 70,565 | 23,702 | 101,087 |
| Age at study (years) |  |  |  |  |
| mean (s.d.) | 62.4 (18.5) | 62.2 (18.5) | 62.1 (18.6) | 62.4 (18.4) |
| range | 0–108 | 0–107 | 0–106 | 0–106 |
| Female, n (%) | 53,904 (46.5) | 33,240 (47.1) | 11,179 (47.2) | 47,583 (47.1) |
| Race and ethnicity, n (%) |  |  |  |  |
| Non-Hispanic white | 93,123 (80.4) | 56,624 (80.2) | 19,083 (80.5) | 81,244 (80.4) |
| Black / African Ameri-can | 4,157 (3.6) | 2,570 (3.6) | 817 (3.4) | 3,663 (3.6) |
| Hispanic / Latino | 4,566 (3.9) | 2,930 (4.2) | 949 (4.0) | 4,062 (4.0) |
| Asian | 2,084 (1.8) | 1,291 (1.8) | 404 (1.7) | 1,844 (1.8) |
| American Indian / Na-tive Alaskan | 717 (0.6) | 465 (0.7) | 157 (0.7) | 705 (0.7) |
| Native Hawaiian / Other Pacific Islander | 115 (0.1) | 64 (0.1) | 33 (0.1) | 118 (0.1) |
| Other or unknown | 11,096 (9.6) | 6,614 (9.4) | 2,255 (9.5) | 9,442 (9.3) |
| Comorbidities, n (%) |  |  |  |  |
| Hypertension | 61,198 (52.8) | 36,527 (51.8) | 12,425 (52.4) | 52,781 (52.2) |
| Atrial fibrillation | 28,905 (24.9) | 15,915 (22.6) | 5,397 (22.8) | 23,421 (23.2) |
| Hyperlipidaemia | 61,806 (53.3) | 37,026 (52.5) | 12,621 (53.2) | 53,480 (52.9) |
| Congestive heart failure | 26,426 (22.8) | 14,266 (20.2) | 4,828 (20.4) | 21,110 (20.9) |
| Myocardial infarction | 12,998 (11.2) | 7,736 (11.0) | 2,658 (11.2) | 11,186 (11.1) |
| Valvular disease | 34,762 (30.0) | 18,647 (26.4) | 6,164 (26.0) | 26,717 (26.4) |
| Peripheral vascular dis-orders | 29,966 (25.9) | 17,060 (24.2) | 5,766 (24.3) | 24,594 (24.3) |
| Chronic pulmonary dis-ease | 28,461 (24.6) | 17,109 (24.2) | 5,643 (23.8) | 24,450 (24.2) |
| Diabetes mellitus | 23,967 (20.7) | 14,297 (20.3) | 4,886 (20.6) | 20,775 (20.6) |
| Renal failure | 22,678 (19.6) | 13,389 (19.0) | 4,443 (18.7) | 19,236 (19.0) |
| Liver disease | 16,377 (14.1) | 9,963 (14.1) | 3,286 (13.9) | 14,289 (14.1) |
| Left ventricular ejection fraction (%) |  |  |  |  |
| mean (s.d.) | 59.2 (10.1) | 59.5 (9.8) | 59.6 (9.7) | 59.4 (9.9) |
| range | 3–100 | 3–100 | 7–89 | 3–100 |

**Figure 2:**
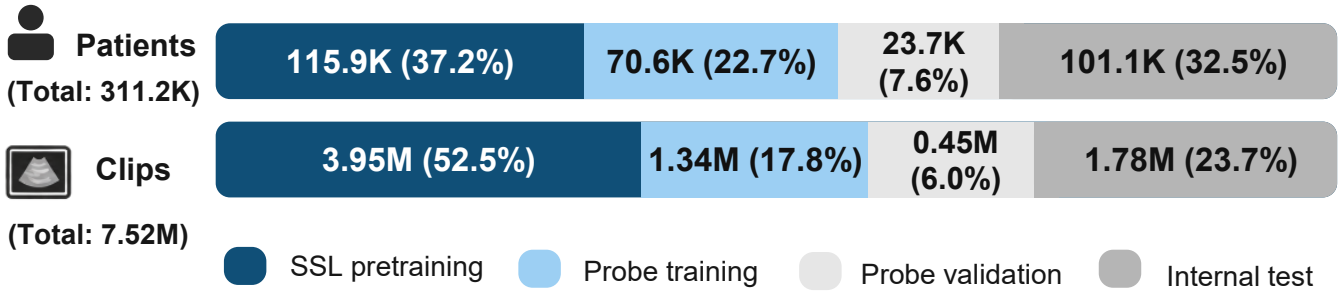
Cohort allocation. Stacked bars show patient and clip counts and proportions by cohort; each internal cohort has one study per patient.

Only B-mode video was used at every stage: self-supervised pretraining, probe training, internal testing, and external evaluation. Color-flow Doppler, spectral Doppler, M-mode, and color M-mode acquisitions were excluded. The downstream models predicted report-derived measurements and findings (derived from B-mode, M-mode, color-flow and spectral Doppler) from B-mode data only. Studies from patients with prior cardiac interventions that could alter structural measurements were excluded from all cohorts used for downstream analyses. These interventions included heart transplantation, aortic-valve prosthesis, mitral- or tricuspid-valve intervention, and left ventricular assist device implantation.

All echocardiograms were acquired and interpreted as part of routine clinical care. Downstream labels were derived retrospectively from the structured measurements and severity grades recorded in the clinical echocardiography report by the interpreting cardiologist. Twenty targets were evaluated: 17 cardiac measurements or findings and three patient characteristics (age, sex, and body mass index), included to assess what the representation captures beyond conventional echocardiographic findings. By prediction type, these comprised 10 continuous, three ordinal (mitral regurgitation, tricuspid regurgitation, and diastolic dysfunction) and seven binary targets. Label definitions, view requirements and plausible-value ranges are given in Appendix A. Task-specific study counts depend on measurement, severity-grade and required-view availability. Cohort characteristics including demographics and comorbidities are given in Table 1. Units and permitted ranges for continuous reference labels are provided in Table 2.

**Table 2:** Definitions, units and permitted ranges for continuous reference labels.

| Target | Unit | Permitted range |
|---|---|---|
| Age at study | years | 18–120 |
| Body mass index | kg/m<sup>2</sup> | 10–75 |
| LV ejection fraction | % | 5–99 |
| LV end-diastolic volume index | mL/m<sup>2</sup> | 15–250 |
| LV stroke volume | mL | 10–250 |
| Global longitudinal strain | % | −40 to −1 |
| RV strain | % | −40 to −1 |
| RV size | cm<sup>2</sup>/m<sup>2</sup> | 2–50 |
| RV systolic pressure | mmHg | 1–150 |
| Aortic root diameter | mm | 20–80 |

Three external datasets were used for out-of-distribution validation: EchoNet-Dynamic, EchoNet-Pediatric (Stanford University) and MIMIC-IV-ECHO v1.0 (Beth Israel Deaconess Medical Center) (Ouyang et al., 2020; Reddy et al., 2023; Gow et al., 2026; Goldberger et al., 2000). No data from these external datasets were used to train, tune, or otherwise develop the institutional encoder or task-specific prediction heads. These datasets are publicly released and used under their respective data-use agreements. Characteristics of the external evaluation cohorts are summarized in Table 3.

**Table 3:** Characteristics of the external cohorts. MIMIC-IV-ECHO counts describe the final feature-extraction cohort after eligible-view, minimum-frame and label-record requirements. All characteristics are summarized per study; LVEF is summarized among studies with an available reported value, and sex was unrecorded for 12 EchoNet-Pediatric studies. Per-target analysis counts are reported in Figure 5. EchoNet-Pediatric characteristics describe the apical four-chamber analysis cohort used for model evaluation; parasternal short-axis clips from the public release were not included.

| Characteristic | MIMIC-IV-ECHO | EchoNet-Dynamic | EchoNet-Pediatric |
|---|---|---|---|
| Clips (n) | 84,747 | 10,030 | 3,284 |
| Studies (n) | 6,980 | 10,030 | 3,176 |
| Patients (n) | 4,492 | 10,030 | 1,598 |
| Age at study (years) |  |  |  |
| mean (s.d.) | 70.7 (13.1) | — | 10.0 (5.5) |
| range | 22–100 | — | 0-18 |
| Female, n (%) | 3,629 (52.0) | — | 1,351 (42.7) |
| Left ventricular ejection fraction (%) |  |  |  |
| mean (s.d.) | 56.2 (12.8) | 55.7 (12.4) | 61.0 (10.4) |
| range | 6–87 | 7–97 | 7–73 |

## 3. Methods

### 3.1. Encoder and self-supervised pretraining

As illustrated in Fig.1(a), the Echo foundation model is first pretrained using the self-supervised paradigm with the masked autoencoder (MAE) framework. The backbone of the encoder (*E_θ_*) adopts ViT-Base architecture (Dosovitskiy et al., 2021) and its weights (*θ*) initialized from VideoMAE v2 (Wang et al., 2023) which is pretrained on natural videos. To accommodate grayscale echocardiographic inputs, the RGB patch-embedding kernels are summed across the input-channel dimension to obtain single-channel kernels.

Each input echocardiogram video clip *X* ∈ R*^T^ ^×H×W^* consists of *T* = 24 frames and each frame is a grayscale image with dimensions *H* = 256 and *W* = 256. The clip is partitioned into non-overlapping 3D patches *p* ∈ R^2^*^×^*^16^*^×^*^16^. The resulting number of embeddings is *N* = 3072, and each patch embedding has dimension *z_j_*∈ R^768^.

During pretraining, tube masking at a ratio of 0.9 uses the same spatial mask across all temporal positions. The encoder processes only visible patches; their latent representations and mask embeddings at missing positions pass to decoder *D_φ_* for reconstruction. Inferring missing content from spatiotemporal context encourages representations capturing relationships among cardiac structures and their motion without clinical labels. The encoder and decoder are jointly optimized using a reconstruction loss computed only over the masked patches as indicated in equation (1). Here, M is the set of masked patch indices, |M| is the number of masked patches, *p_j_* is the target patch and *p̂_j_* = *D_φ_*(*z_j_*) is its reconstruction.

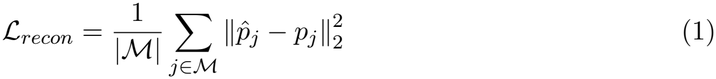

Restricting the loss to missing content focuses learning on contextual prediction rather than reconstruction of patches already available to the encoder. After pretraining, the decoder is discarded, and the encoder is retained for downstream prediction.

### 3.2. Probing to downstream targets

The spirit of the foundation model is extracting feature representation that can be leveraged on all the downstream tasks with limited training or even in zero-shot manner. A head was trained for each of the 20 targets defined in Section 2.

After pretraining (Figure 1b), encoder weights *θ^∗^* remained fixed while a lightweight multilayer perceptron (MLP) was trained per downstream task. Mean-pooling all *N* patch embeddings yielded the lower-dimensional clip representation *z̅* supplied to each head. Ordinal tasks used a rank-consistent ordinal head (Shi et al., 2023), binary tasks used a two-logit classification head, and continuous tasks used a regression head trained with mean squared error loss. Each target used only clips from its predefined eligible views (Appendix A.3). Predictions were averaged across each study’s eligible clips; all metrics are study-level. Table 4 compares single-view and all-eligible-view performance using the same task-specific heads without retraining. For each threshold-based task, the operating point was selected at the study level on the probe-validation cohort.

**Table 4:** Performance by single view. Study-level results using one view at a time are shown alongside the all-eligible-views results from the main text: Pearson r above mean absolute error in native units for continuous targets, and AUROC at the specified clinical threshold for categorical targets. Heads were trained jointly across each target’s eligible views, not separately by view. Dashes indicate ineligible views. Counts refer to the all-views analysis; single-view analyses include only studies with that view, so study sets may differ across columns.

| Target | A2C | A3C | A4C | A4C-RV | PLAX-LV | PLAX-zAV | All views | Studies |
|---|---|---|---|---|---|---|---|---|
| *Echocardiographic targets* |  |  |  |  |  |  |  |  |
| LV ejection fraction (%) | 0.849<br>4.01 | 0.851<br>3.96 | 0.849<br>3.99 | — | 0.840<br>4.03 | — | 0.860<br>3.87 | 92,104 |
| LV end-diastolic volume index (mL/m<sup>2</sup>) | 0.843<br>8.33 | 0.838<br>8.41 | 0.840<br>8.37 | — | 0.814<br>8.93 | — | 0.853<br>8.17 | 42,293 |
| LV stroke volume (mL) | 0.745<br>11.07 | 0.753<br>10.89 | 0.747<br>10.92 | — | 0.747<br>11.24 | — | 0.777<br>10.71 | 81,032 |
| Global longitudinal strain (%) | 0.882<br>1.36 | 0.882<br>1.35 | 0.876<br>1.39 | — | 0.835<br>1.60 | — | 0.888<br>1.33 | 3,981 |
| RV free-wall strain (%) | — | — | 0.744<br>3.35 | 0.763<br>3.20 | — | — | 0.762<br>3.24 | 5,146 |
| RV size (cm<sup>2</sup>/m<sup>2</sup>) | — | — | 0.713<br>1.69 | 0.735<br>1.65 | — | — | 0.734<br>1.66 | 8,945 |
| RV systolic pressure (mmHg) | — | — | 0.748<br>5.50 | 0.745<br>5.60 | — | — | 0.750<br>5.52 | 64,250 |
| Aortic root diameter (mm) | — | — | — | — | 0.864<br>2.07 | 0.866<br>2.04 | 0.878<br>1.97 | 39,461 |
| Mitral regurgitation, ≥ moderate | 0.938 | 0.936 | 0.931 | — | 0.927 | — | 0.946 | 91,938 |
| Tricuspid regurgitation, ≥ moderate | — | — | 0.943 | 0.945 | — | — | 0.947 | 88,500 |
| Diastolic dysfunction, grade ≥ 2 | 0.903 | 0.902 | 0.907 | 0.899 | 0.902 | — | 0.914 | 51,846 |
| Hypertrophic cardiomyopathy | 0.981 | 0.983 | 0.981 | — | 0.971 | — | 0.984 | 99,973 |
| Aortic stenosis, ≥ moderate | — | 0.949 | — | — | 0.953 | 0.961 | 0.963 | 74,262 |
| Aortic regurgitation, ≥ moderate | — | 0.886 | — | — | 0.877 | 0.879 | 0.906 | 82,703 |
| Pericardial effusion | 0.924 | 0.937 | 0.952 | 0.937 | 0.949 | — | 0.958 | 91,594 |
| Regional wall-motion abnormality | 0.925 | 0.921 | 0.920 | — | 0.913 | — | 0.935 | 89,338 |
| Elevated right atrial pressure | — | — | 0.925 | 0.918 | — | — | 0.926 | 79,000 |
| *Patient characteristics* |  |  |  |  |  |  |  |  |
| Age (years) | 0.908<br>5.36 | 0.917<br>5.11 | 0.917<br>5.11 | — | 0.914<br>5.26 | — | 0.926<br>4.90 | 97,254 |
| Body mass index (kg/m<sup>2</sup>) | 0.818<br>2.91 | 0.822<br>2.83 | 0.822<br>2.84 | — | 0.836<br>2.81 | — | 0.852<br>2.70 | 97,399 |
| Sex (male) | 0.990 | 0.992 | 0.992 | — | 0.989 | — | 0.994 | 99,965 |

## 4. Experiments and Results

### 4.1. Benchmark against supervised model

We benchmarked Echo-MAE’s fixed pretrained representation and lightweight heads against internal end-to-end supervised multitask learning on the same targets. The supervised reference was an internally developed 20-head multitask extension of a published single-channel S3D framework (Xie et al., 2018; Anisuzzaman et al., 2026), trained end to end from random initialization using eligible studies from the probe-training cohort and their labels. S3D checkpoint selection minimized validation loss. Both pipelines used the same predefined downstream cohort splits and reference labels, subject to model-specific input-eligibility requirements. Echo-MAE performance in Figure 3 and Tables 5 and 6 is reported on all eligible test studies for each target (Appendix A.3), with S3D overlaid in Figure 3 on its eligible test studies. Paired comparisons used studies with predictions from both models and available reference labels (3,981–99,973 per target), assessing mean absolute error (MAE) for continuous targets and AUROC for ordinal-threshold and binary targets. Differences were significant when 95% confidence intervals from paired study-level bootstrap resampling excluded zero (Appendix A.9).

**Figure 3:**
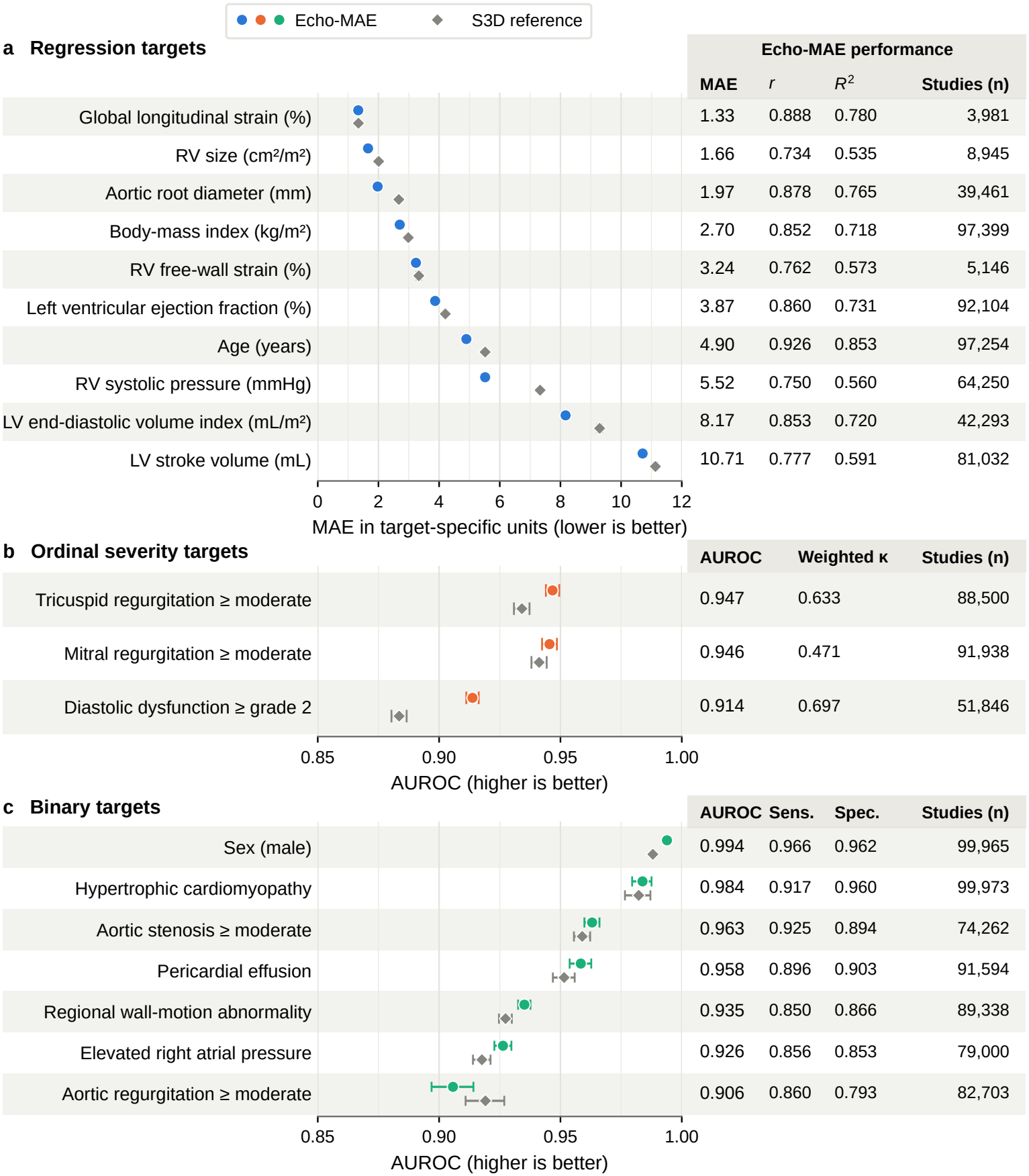
Echo-MAE performance across 20 downstream targets on the held-out test cohort. Echo-MAE uses a frozen pretrained encoder with independently trained two-layer task-specific heads; S3D is an end-to-end supervised multitask reference. (a) Ten continuous targets: MAE in native units, Pearson correlation (r) and R^2^. (b) Three ordinal targets: AUROC at indicated severity thresholds and quadratic-weighted Cohen’s *κ* across all grades. (c) Seven binary targets: AUROC, with sensitivity and specificity at operating points selected on the probe-validation cohort. Numerical annotations and study counts refer to Echo-MAE. Bars show 95% bootstrap confidence intervals (10,000 study-level resamples).

**Table 5:** Performance of Echo-MAE on the held-out test cohort: (a) continuous targets. Point estimate with its 95% bootstrap interval on the line below (ViT-Base, 3.9M pretraining clips, MLP heads).

| Target | Studies | Pearson *r* | *R*<sup>2</sup> | MAE |
|---|---|---|---|---|
| LV ejection fraction (%) | 92,104 | 0.860<br>0.857–0.863 | 0.731<br>0.726–0.735 | 3.87<br>3.85–3.89 |
| Age (years) | 97,254 | 0.926<br>0.925–0.927 | 0.853<br>0.851–0.855 | 4.90<br>4.87–4.92 |
| Global longitudinal strain (%) | 3,981 | 0.888<br>0.878–0.898 | 0.780<br>0.762–0.796 | 1.33<br>1.30–1.37 |
| Aortic root diameter (mm) | 39,461 | 0.878<br>0.875–0.880 | 0.765<br>0.760–0.769 | 1.97<br>1.96–1.99 |
| Body-mass index (kg/m<sup>2</sup>) | 97,399 | 0.852<br>0.850–0.855 | 0.718<br>0.714–0.722 | 2.70<br>2.69–2.72 |
| LV end-diastolic volume index (mL/m<sup>2</sup>) | 42,293 | 0.853<br>0.849–0.857 | 0.720<br>0.713–0.726 | 8.17<br>8.10–8.24 |
| LV stroke volume (mL) | 81,032 | 0.777<br>0.774–0.780 | 0.591<br>0.587–0.596 | 10.71<br>10.64–10.77 |
| RV free-wall strain (%) | 5,146 | 0.762<br>0.749–0.775 | 0.573<br>0.555–0.590 | 3.24<br>3.16–3.31 |
| RV systolic pressure (mmHg) | 64,250 | 0.750<br>0.745–0.755 | 0.560<br>0.553–0.567 | 5.52<br>5.47–5.56 |
| RV size (cm<sup>2</sup>/m<sup>2</sup>) | 8,945 | 0.734<br>0.720–0.747 | 0.535<br>0.517–0.554 | 1.66<br>1.63–1.69 |

**Table 6:** Performance of Echo-MAE on the held-out test cohort: (b) ordinal and binary targets. Sensitivity and specificity at the probe-validation operating point; weighted κ for the ordinal targets only.

| Target | Studies | AUROC | Sensitivity | Specificity | *κ<sub>w</sub>* |
|---|---|---|---|---|---|
| Mitral regurgita-tion ≥ moderate | 91,938 | 0.946<br>0.942–0.949 | 0.872<br>0.861–0.882 | 0.876<br>0.874–0.878 | 0.471<br>0.452–0.490 |
| Tricuspid regurgi-tation ≥ moder-ate | 88,500 | 0.947<br>0.944–0.949 | 0.881<br>0.872–0.890 | 0.866<br>0.864–0.868 | 0.633<br>0.619–0.647 |
| Diastolic dysfunc-tion ≥ grade 2 | 51,846 | 0.914<br>0.911–0.916 | 0.846<br>0.841–0.852 | 0.809<br>0.805–0.813 | 0.697<br>0.691–0.704 |
| Sex (male) | 99,965 | 0.994<br>0.994–0.994 | 0.966<br>0.964–0.967 | 0.962<br>0.961–0.964 | — |
| Hypertrophic car-diomyopathy | 99,973 | 0.984<br>0.980–0.988 | 0.917<br>0.898–0.935 | 0.960<br>0.959–0.962 | — |
| Aortic stenosis ≥ moderate | 74,262 | 0.963<br>0.960–0.966 | 0.925<br>0.916–0.933 | 0.894<br>0.892–0.896 | — |
| Pericardial effu-sion | 91,594 | 0.958<br>0.954–0.963 | 0.896<br>0.884–0.908 | 0.903<br>0.901–0.905 | — |
| Regional wall-motion abnormal-ity | 89,338 | 0.935<br>0.933–0.938 | 0.850<br>0.844–0.857 | 0.866<br>0.864–0.869 | — |
| Elevated RA pres-sure | 79,000 | 0.926<br>0.923–0.930 | 0.856<br>0.847–0.866 | 0.853<br>0.850–0.855 | — |
| Aortic regurgita-tion ≥ moderate | 82,703 | 0.906<br>0.897–0.914 | 0.860<br>0.839–0.880 | 0.793<br>0.790–0.795 | — |

Echo-MAE performed significantly better than S3D on 17 of 20 targets, comprising 14 of the 17 echocardiographic targets and all three patient-characteristic targets. S3D performed significantly better on aortic regurgitation (ΔAUROC = −0.013; 95% CI, −0.020 to −0.007), while differences for global longitudinal strain and hypertrophic cardiomyopathy were unresolved (Figure 7). For continuous measurements, Echo-MAE achieved lower MAE for left ventricular ejection fraction (LVEF; ΔMAE = −0.34 percentage points; 95% CI, −0.35 to −0.32), right ventricular systolic pressure (−1.81 mmHg; 95% CI, −1.85 to −1.78), left ventricular end-diastolic volume index (−1.12 mL/m^2^; 95% CI, −1.17 to −1.08) and aortic root diameter (−0.70 mm; 95% CI, −0.72 to −0.69). Across categorical targets, AUROC differences ranged from −0.013 to +0.030. All differences are expressed as Echo-MAE minus S3D; negative ΔMAE and positive ΔAUROC favor Echo-MAE. This benchmark compares two training approaches that also differ in architecture, model size and initialization; it does not isolate the effect of self-supervised pretraining.

Across the eight cardiac measurements, Echo-MAE achieved correlations ranging from 0.734 to 0.888 (Figure 3a, Table 5). LVEF reached *r* = 0.860 (95% CI, 0.857 to 0.863), with a mean absolute error of 3.87 percentage points (95% CI, 3.85 to 3.89) across 92,104 held-out studies. For global longitudinal strain, a prediction head trained on 2,677 labeled studies achieved *r* = 0.888 (95% CI, 0.878 to 0.898) and a mean absolute error of 1.33 percentage points (95% CI, 1.30 to 1.37) across 3,981 held-out studies.

For ordinal severity grading, quadratic-weighted Cohen’s *κ* was 0.697 (95% CI, 0.691 to 0.704) for diastolic dysfunction, 0.633 (95% CI, 0.619 to 0.647) for tricuspid regurgitation and 0.471 (95% CI, 0.452 to 0.490) for mitral regurgitation. AUROCs at the task-specific clinical thresholds ranged from 0.914 to 0.947 (Figure 3b, Table 6). Four-grade confusion matrices showed adjacent-grade errors in 74% of mitral and 78% of tricuspid regurgitation errors, predominantly under-grading (Figure 8e,f). The grading errors may partly reflect strong class imbalance and reference grades that integrate Doppler information unavailable to a B-mode-only model.

Hypertrophic cardiomyopathy AUROC was 0.984 (95% CI, 0.980 to 0.988), with 845 positive test studies (0.85%). AUROC was 0.963 (95% CI, 0.960 to 0.966) for aortic stenosis and 0.906 (95% CI, 0.897 to 0.914) for aortic regurgitation, both evaluated at the at-least-moderate severity threshold (Figure 3c, Table 6). Additional patient-characteristic results (age, sex and body mass index) appear in Figure 3 and Tables 5 and 6.

### 4.2. Benchmark against external pretrained encoders

To compare frozen representations under matched downstream supervision outside Mayo Clinic, we benchmarked Echo-MAE against two foundation models, EchoPrime (Vukadinovic et al., 2026) and EchoJEPA (Munim et al., 2026), and the supervised multitask model PanEcho (Holste et al., 2025). The comparator encoders used their published spatial preprocessing and temporal sampling settings. For all encoders, which remained frozen, one centered temporal window was sampled per clip, representations were mean-pooled, and heads were trained independently with a common architecture and training procedure.

Each encoder received new heads trained on the development data of each external dataset and was evaluated on identical held-out studies with identical reference labels (Figure 4). EchoNet-Dynamic used its official training, validation and test splits, while EchoNet-Pediatric used ten patient-disjoint folds (Ouyang et al., 2020; Reddy et al., 2023). Available documentation does not identify either dataset as having been used to train the evaluated encoders. MIMIC-IV-ECHO provided broader target coverage with patient-disjoint development and test sets (Gow et al., 2026; Goldberger et al., 2000). Results were analyzed separately as a sensitivity analysis because EchoJEPA’s self-supervised pretraining included MIMIC-IV-ECHO test images (Munim et al., 2026). Unlike external transfer with unchanged internally trained heads, these comparisons used local supervision.

**Figure 4:**
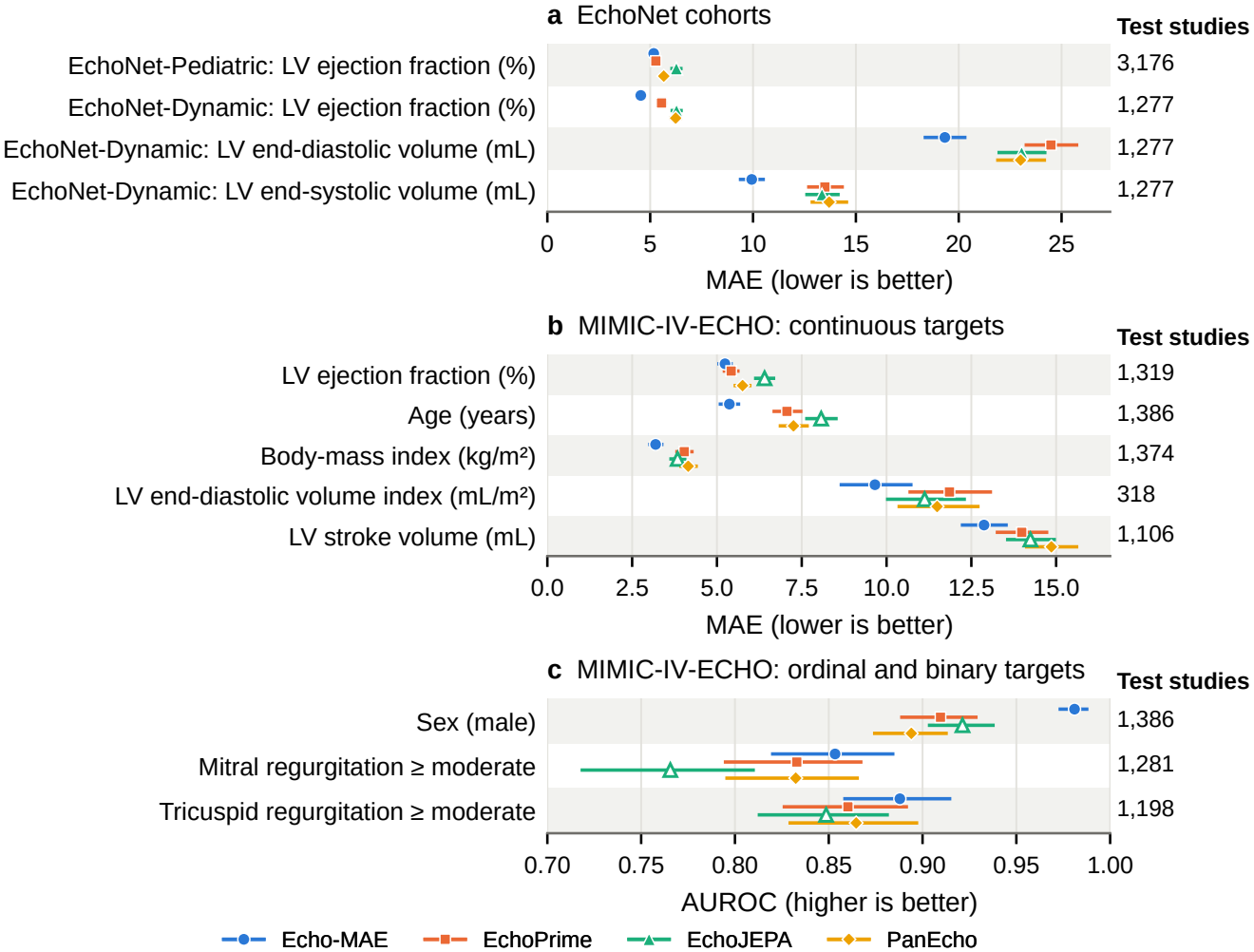
Frozen encoders with new heads trained on each dataset’s development split and tested on identical held-out studies. (a) EchoNet-Pediatric (pooled ten-fold out-of-fold predictions) and EchoNet-Dynamic (official test split). (b, c) MIMIC-IV-ECHO continuous and categorical targets. Metrics: native-unit MAE (continuous) and AUROC (categorical); bars: marginal 95% bootstrap intervals. Hollow EchoJEPA markers indicate pretraining on MIMIC-IV-ECHO images, including test images.

On EchoNet-Dynamic, Echo-MAE achieved the lowest mean absolute error for all three targets: ejection fraction, 4.54 percentage points (95% CI, 4.34 to 4.75), compared with 5.55–6.28 for the comparators; end-diastolic volume, 19.3 mL (95% CI, 18.3 to 20.4); and end-systolic volume, 9.9 mL (95% CI, 9.3 to 10.6) (Figure 4a). All nine paired differences in MAE favored Echo-MAE, with unadjusted 95% confidence intervals excluding zero.

On EchoNet-Pediatric, ten-fold patient-disjoint cross-validation yielded pooled out-of-fold ejection-fraction MAEs of 5.17 percentage points for Echo-MAE and 5.28 for EchoPrime. The difference was unresolved (ΔMAE = −0.10 percentage points; paired 95% CI, −0.27 to +0.06). Echo-MAE achieved lower MAE than PanEcho and EchoJEPA, whose MAEs were 5.66 and 6.27 percentage points, respectively, with both paired confidence intervals excluding zero (Figure 4a).

The additional MIMIC-IV-ECHO evaluation covered five echocardiographic targets and three patient characteristics. Echo-MAE had the best primary-metric point estimate across all eight targets, assessed by MAE for continuous targets and AUROC for sex and the at-least-moderate mitral- and tricuspid-regurgitation thresholds (Figure 4b,c). All 24 paired differences favored Echo-MAE, with unadjusted 95% confidence intervals excluding zero. Tables 7 and 8 report Pearson correlation, root-mean-square error, weighted *κ* and all paired comparisons; Pearson correlation gave unchanged continuous-target conclusions. The appendix presents a supporting comparison using institutionally trained and evaluated heads (Figure 9).

**Table 7:** Frozen encoders under dataset-specific supervision (Figure 4): every metric for each encoder on identical held-out studies, point estimate with its 95% bootstrap interval on the line below. *^∗^*EchoJEPA was self-supervised on MIMIC-IV-ECHO images, including test images.

| Target and metric | Echo-MAE | EchoPrime | EchoJEPA | PanEcho |
|---|---|---|---|---|
| **EchoNet-Pediatric** |  |  |  |  |
| LVEF (%), *n* = 3,176 |  |  |  |  |
| MAE | 5.171<br>4.961–5.390 | 5.275<br>5.068–5.481 | 6.272<br>5.977–6.574 | 5.659<br>5.425–5.895 |
| *r* | 0.750<br>0.714–0.780 | 0.734<br>0.695–0.767 | 0.550<br>0.495–0.596 | 0.658<br>0.611–0.698 |
| RMSE | 6.960<br>6.628–7.303 | 7.113<br>6.753–7.473 | 8.713<br>8.222–9.211 | 7.875<br>7.474–8.278 |
| **EchoNet-Dynamic** |  |  |  |  |
| LVEF (%), *n* = 1,277 |  |  |  |  |
| MAE | 4.542<br>4.338–4.746 | 5.552<br>5.294–5.818 | 6.280<br>5.989–6.584 | 6.239<br>5.934–6.553 |
| *r* | 0.875<br>0.859–0.890 | 0.800<br>0.774–0.823 | 0.740<br>0.709–0.767 | 0.720<br>0.683–0.753 |
| RMSE | 5.925<br>5.635–6.221 | 7.343<br>6.969–7.719 | 8.246<br>7.861–8.636 | 8.489<br>8.044–8.950 |
| LVEDV (mL), *n* = 1,277 |  |  |  |  |
| MAE | 19.326<br>18.293–20.377 | 24.483<br>23.203–25.813 | 23.060<br>21.883–24.266 | 23.008<br>21.820–24.246 |
| *r* | 0.802<br>0.770–0.829 | 0.669<br>0.619–0.714 | 0.718<br>0.678–0.753 | 0.711<br>0.664–0.753 |
| RMSE | 27.323<br>25.244–29.580 | 34.069<br>31.471–36.850 | 31.933<br>29.623–34.381 | 32.130<br>29.889–34.457 |
| LVESV (mL), *n* = 1,277 |  |  |  |  |
| MAE | 9.936<br>9.310–10.576 | 13.494<br>12.628–14.416 | 13.353<br>12.538–14.213 | 13.700<br>12.797–14.625 |
| *r* | 0.903<br>0.883–0.920 | 0.812<br>0.773–0.844 | 0.824<br>0.786–0.857 | 0.793<br>0.746–0.831 |
| RMSE | 15.369<br>13.806–17.118 | 21.092<br>18.966–23.361 | 20.419<br>18.687–22.248 | 21.861<br>19.497–24.459 |
| **MIMIC-IV-ECHO** |  |  |  |  |
| LVEF (%), *n* = 1,319 |  |  |  |  |
| MAE | 5.238<br>5.011–5.466 | 5.420<br>5.169–5.667 | 6.404<sup>*</sup><br>6.093–6.718 | 5.756<br>5.490–6.019 |
| *r* | 0.846<br>0.819–0.867 | 0.833<br>0.804–0.857 | 0.755<sup>*</sup><br>0.718–0.786 | 0.819<br>0.788–0.844 |
| RMSE | 6.591<br>6.322–6.853 | 6.893<br>6.579–7.200 | 8.191<sup>*</sup><br>7.797–8.582 | 7.308<br>6.979–7.630 |
| Age (years), *n* = 1,386 |  |  |  |  |
| MAE | 5.366<br>5.051–5.685 | 7.064<br>6.637–7.521 | 8.073<sup>*</sup><br>7.600–8.560 | 7.257<br>6.820–7.708 |
| *r* | 0.863<br>0.846–0.878 | 0.755<br>0.713–0.789 | 0.675<sup>*</sup><br>0.636–0.711 | 0.732<br>0.699–0.762 |
| RMSE | 6.840<br>6.431–7.265 | 8.901<br>8.297–9.561 | 10.055<sup>*</sup><br>9.386–10.776 | 9.208<br>8.616–9.823 |
| BMI (kg/m<sup>2</sup>), *n* = 1,374 |  |  |  |  |
| MAE | 3.191<br>2.974–3.422 | 4.035<br>3.771–4.313 | 3.841<sup>*</sup><br>3.595–4.099 | 4.153<br>3.888–4.436 |
| *r* | 0.796<br>0.763–0.826 | 0.689<br>0.649–0.724 | 0.717<sup>*</sup><br>0.678–0.751 | 0.669<br>0.625–0.708 |
| RMSE | 4.644<br>4.231–5.072 | 5.672<br>5.209–6.144 | 5.384<sup>*</sup><br>4.955–5.828 | 5.767<br>5.304–6.248 |
| LVEDVi (mL/m<sup>2</sup>), *n* = 318 |  |  |  |  |
| MAE | 9.658<br>8.617–10.767 | 11.855<br>10.645–13.111 | 11.124<sup>*</sup><br>9.984–12.340 | 11.492<br>10.323–12.743 |
| *r* | 0.775<br>0.705–0.833 | 0.653<br>0.547–0.746 | 0.699<sup>*</sup><br>0.622–0.767 | 0.690<br>0.606–0.760 |
| RMSE | 13.758<br>11.471–16.369 | 16.373<br>13.983–18.896 | 15.530<sup>*</sup><br>12.954–18.294 | 15.822<br>13.370–18.433 |
| LV SV (mL), *n* = 1,106 |  |  |  |  |
| MAE | 12.874<br>12.189–13.575 | 13.986<br>13.219–14.770 | 14.242<sup>*</sup><br>13.522–14.993 | 14.860<br>14.083–15.653 |
| *r* | 0.649<br>0.606–0.689 | 0.576<br>0.522–0.625 | 0.571<sup>*</sup><br>0.520–0.617 | 0.534<br>0.480–0.584 |
| RMSE | 17.210<br>16.124–18.375 | 18.645<br>17.393–19.936 | 18.651<sup>*</sup><br>17.470–19.895 | 19.327<br>18.157–20.526 |
| Sex (male), *n* = 1,386 |  |  |  |  |
| AUROC | 0.981<br>0.972–0.988 | 0.910<br>0.888–0.929 | 0.921<sup>*</sup><br>0.903–0.938 | 0.894<br>0.874–0.913 |
| MR ≥ moderate, *n* = 1,281 |  |  |  |  |
| AUROC | 0.853<br>0.819–0.885 | 0.833<br>0.794–0.868 | 0.766<sup>*</sup><br>0.718–0.811 | 0.832<br>0.795–0.866 |
| *κ<sub>w</sub>* | 0.355<br>0.259–0.444 | 0.224<br>0.149–0.302 | 0.111<sup>*</sup><br>0.049–0.174 | 0.194<br>0.123–0.278 |
| TR ≥ moderate, *n* = 1,198 |  |  |  |  |
| AUROC | 0.888<br>0.858–0.915 | 0.860<br>0.825–0.892 | 0.849<sup>*</sup><br>0.812–0.882 | 0.865<br>0.829–0.898 |
| *κ<sub>w</sub>* | 0.570<br>0.445–0.673 | 0.469<br>0.355–0.566 | 0.514<sup>*</sup><br>0.400–0.607 | 0.499<br>0.374–0.604 |

**Table 8:** Paired differences for Table 7: Echo-MAE minus each comparator, oriented so that a positive value favours Echo-MAE (MAE and RMSE sign-flipped), with the paired 95% bootstrap interval below. Every difference whose interval excludes zero favours Echo-MAE; n.s., interval includes zero. Intervals are not adjusted for multiplicity.

| Target and metric | vs EchoPrime | vs EchoJEPA | vs PanEcho |
|---|---|---|---|
| **EchoNet-Pediatric** |  |  |  |
| LVEF (%), *n* = 3,176 |  |  |  |
| MAE | +0.104 n.s.<br>−0.062, +0.270 | +1.102<br>+0.926, +1.280 | +0.488<br>+0.317, +0.659 |
| *r* | +0.016 n.s.<br>−0.006, +0.040 | +0.200<br>+0.171, +0.232 | +0.092<br>+0.066, +0.120 |
| RMSE | +0.153 n.s.<br>−0.106, +0.412 | +1.753<br>+1.483, +2.016 | +0.915<br>+0.657, +1.172 |
| **EchoNet-Dynamic** |  |  |  |
| LVEF (%), *n* = 1,277 |  |  |  |
| MAE | +1.010<br>+0.768, +1.252 | +1.738<br>+1.481, +1.992 | +1.697<br>+1.406, +1.979 |
| *r* | +0.075<br>+0.057, +0.094 | +0.136<br>+0.114, +0.158 | +0.155<br>+0.127, +0.186 |
| RMSE | +1.417<br>+1.107, +1.719 | +2.321<br>+2.012, +2.626 | +2.564<br>+2.165, +2.960 |
| LVEDV (mL), *n* = 1,277 |  |  |  |
| MAE | +5.157<br>+4.108, +6.212 | +3.734<br>+2.843, +4.676 | +3.682<br>+2.619, +4.707 |
| *r* | +0.132<br>+0.099, +0.170 | +0.084<br>+0.060, +0.108 | +0.091<br>+0.056, +0.127 |
| RMSE | +6.745<br>+5.163, +8.430 | +4.610<br>+3.409, +5.869 | +4.807<br>+3.134, +6.447 |
| LVESV (mL), *n* = 1,277 |  |  |  |
| MAE | +3.558<br>+2.845, +4.306 | +3.417<br>+2.755, +4.116 | +3.764<br>+2.955, +4.558 |
| *r* | +0.091<br>+0.065, +0.122 | +0.079<br>+0.053, +0.108 | +0.110<br>+0.076, +0.153 |
| RMSE | +5.723<br>+4.303, +7.262 | +5.050<br>+3.831, +6.355 | +6.493<br>+4.667, +8.436 |
| **MIMIC-IV-ECHO** |  |  |  |
| LVEF (%), *n* = 1,319 |  |  |  |
| MAE | +0.182<br>+0.056, +0.309 | +1.167<br>+0.948, +1.389 | +0.518<br>+0.362, +0.668 |
| *r* | +0.013<br>+0.004, +0.022 | +0.091<br>+0.073, +0.110 | +0.027<br>+0.017, +0.038 |
| RMSE | +0.302<br>+0.152, +0.454 | +1.600<br>+1.338, +1.877 | +0.718<br>+0.536, +0.897 |
| Age (years), *n* = 1,386 |  |  |  |
| MAE | +1.698<br>+1.412, +1.999 | +2.707<br>+2.387, +3.030 | +1.891<br>+1.618, +2.163 |
| *r* | +0.108<br>+0.080, +0.142 | +0.188<br>+0.158, +0.220 | +0.130<br>+0.108, +0.154 |
| RMSE | +2.061<br>+1.671, +2.474 | +3.216<br>+2.807, +3.659 | +2.368<br>+2.030, +2.695 |
| BMI (kg/m<sup>2</sup>), *n* = 1,374 |  |  |  |
| MAE | +0.844<br>+0.706, +0.982 | +0.650<br>+0.536, +0.766 | +0.962<br>+0.820, +1.103 |
| *r* | +0.108<br>+0.087, +0.130 | +0.080<br>+0.060, +0.100 | +0.127<br>+0.104, +0.152 |
| RMSE | +1.028<br>+0.843, +1.216 | +0.740<br>+0.587, +0.894 | +1.122<br>+0.929, +1.316 |
| LVEDVi (mL/m<sup>2</sup>), *n* = 318 |  |  |  |
| MAE | +2.197<br>+1.509, +2.924 | +1.465<br>+0.884, +2.041 | +1.833<br>+1.204, +2.468 |
| *r* | +0.122<br>+0.063, +0.195 | +0.076<br>+0.041, +0.111 | +0.085<br>+0.035, +0.139 |
| RMSE | +2.615<br>+1.655, +3.727 | +1.773<br>+1.002, +2.591 | +2.064<br>+1.113, +3.045 |
| LV SV (mL), *n* = 1,106 |  |  |  |
| MAE | +1.112<br>+0.738, +1.502 | +1.368<br>+1.015, +1.726 | +1.986<br>+1.532, +2.440 |
| *r* | +0.073<br>+0.046, +0.101 | +0.078<br>+0.056, +0.102 | +0.115<br>+0.083, +0.148 |
| RMSE | +1.434<br>+1.001, +1.867 | +1.441<br>+1.067, +1.814 | +2.117<br>+1.624, +2.607 |
| Sex (male), *n* = 1,386 |  |  |  |
| AUROC | +0.071<br>+0.055, +0.090 | +0.060<br>+0.045, +0.076 | +0.087<br>+0.071, +0.104 |
| MR ≥ moderate, *n* = 1,281 |  |  |  |
| AUROC | +0.020<br>+0.003, +0.039 | +0.088<br>+0.061, +0.116 | +0.021<br>+0.001, +0.043 |
| *κ<sub>w</sub>* | +0.131<br>+0.065, +0.198 | +0.244<br>+0.169, +0.323 | +0.162<br>+0.057, +0.260 |
| TR ≥ moderate, *n* = 1,198 |  |  |  |
| AUROC | +0.028<br>+0.008, +0.047 | +0.039<br>+0.017, +0.063 | +0.023<br>+0.002, +0.046 |
| *κ<sub>w</sub>* | +0.101<br>+0.027, +0.172 | +0.055 n.s.<br>−0.023, +0.131 | +0.071 n.s.<br>−0.004, +0.141 |

### 4.3. Cross-site generalization

We assessed cross-site generalization on MIMIC-IV-ECHO, EchoNet-Dynamic and EchoNet-Pediatric using the institutionally trained encoder, heads and internal probe-validation operating points unchanged, without site-specific retraining, recalibration or threshold re-selection.

For LVEF, correlations were 0.852 (95% CI, 0.845 to 0.860) on MIMIC-IV-ECHO, 0.847 (95% CI, 0.839 to 0.855) on EchoNet-Dynamic and 0.771 (95% CI, 0.747 to 0.793) on EchoNet-Pediatric (Figure 5). The pediatric cohort (ages 0–18 years) was substantially younger than the internal cohort. Discrimination for reduced LVEF, defined by a reference value below 40%, was also retained across the three datasets, with AUROCs ranging from 0.969 to 0.982.

**Figure 5:**
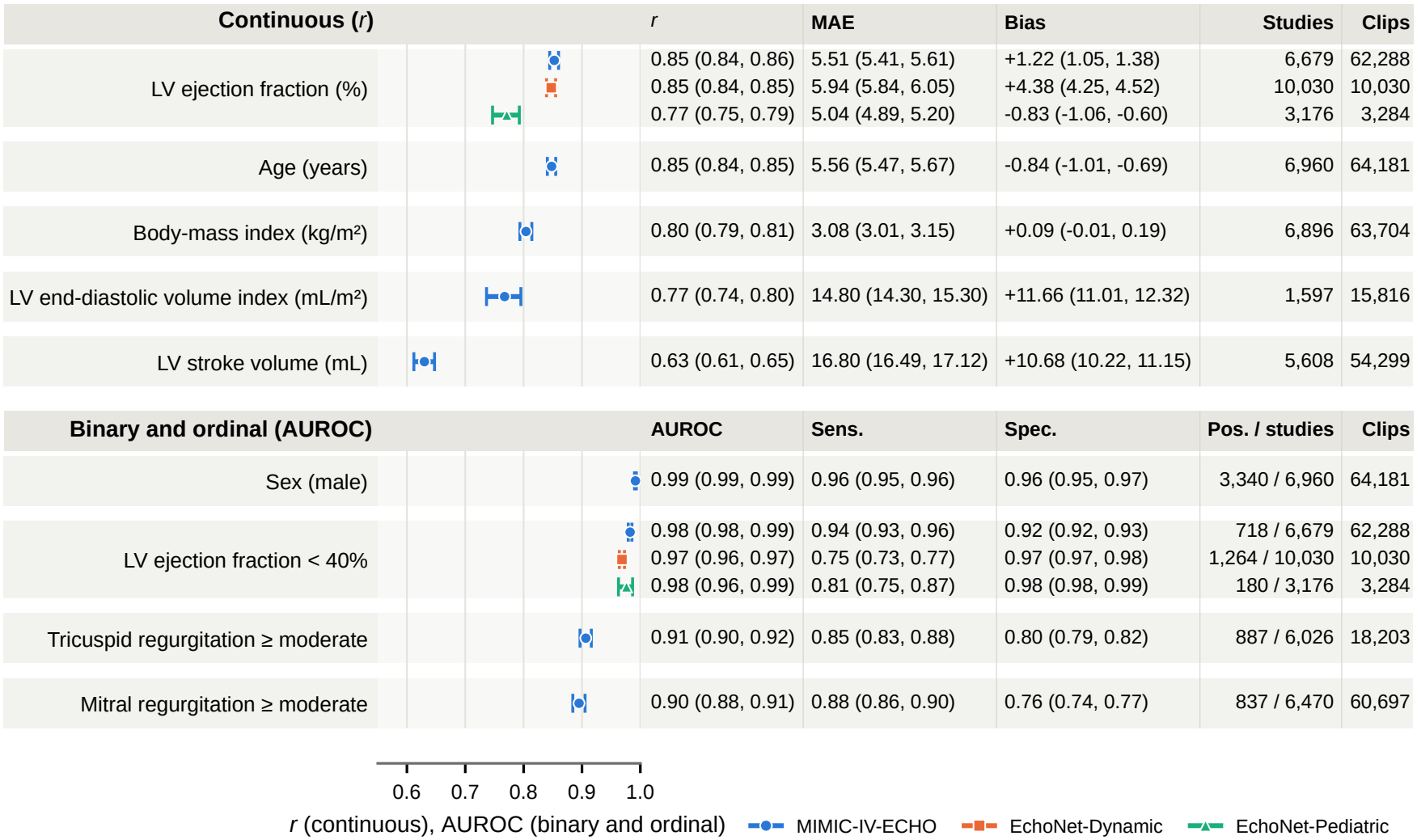
Cross-site transfer without retraining. The institutionally trained encoder, task-specific heads and operating points were applied unchanged to MIMIC-IV-ECHO, EchoNet-Dynamic and EchoNet-Pediatric. Continuous targets: Pearson r, with MAE and mean bias (prediction minus reference) annotated; categorical targets: AUROC, with sensitivity and specificity. Reduced LVEF (reference *<*40%) was assessed using the internally selected prediction threshold of 50.55%; regurgitation AUROCs use ≥moderate severity. Points show estimates; bars show 95% bootstrap confidence intervals (10,000 study-level resamples).

MIMIC-IV-ECHO evaluation covered eight targets harmonized with internal definitions: five echocardiographic targets and three patient characteristics. Beyond LVEF, correlations were 0.767 for LV end-diastolic volume index and 0.630 for LV stroke volume. AUROCs for at-least-moderate tricuspid and mitral regurgitation were 0.907 and 0.895, respectively, while quadratic-weighted *κ* across the full severity grades was 0.481 and 0.367, respectively. Figure 5 also reports age, sex and body mass index as patient characteristics.

Mean prediction bias varied across cohorts despite retained discrimination. LVEF bias (prediction minus reference) was −0.39 percentage points on the internal test cohort and −0.83 to +4.38 externally. Predicted-to-reference standard-deviation ratios were 0.78 internally and 0.69–0.73 externally, indicating that internal range compression persisted externally. Positive mean biases were also observed for LV end-diastolic volume index (+11.66 mL/m^2^) and LV stroke volume (+10.68 mL) on MIMIC-IV-ECHO. At the unchanged LVEF operating point, sensitivity and specificity on EchoNet-Dynamic were 0.751 and 0.975, respectively, compared with 0.946 and 0.950 internally, illustrating that strong discrimination did not ensure consistent operating-point performance across cohorts.

### 4.4. Ablation studies

We examined how pretraining domain and data scale, encoder capacity and downstream label budget affect representation quality under a common frozen-probe protocol (Figure 6), holding prediction-head architecture, loss functions, sample weighting, validation and test cohorts fixed.

**Figure 6:**
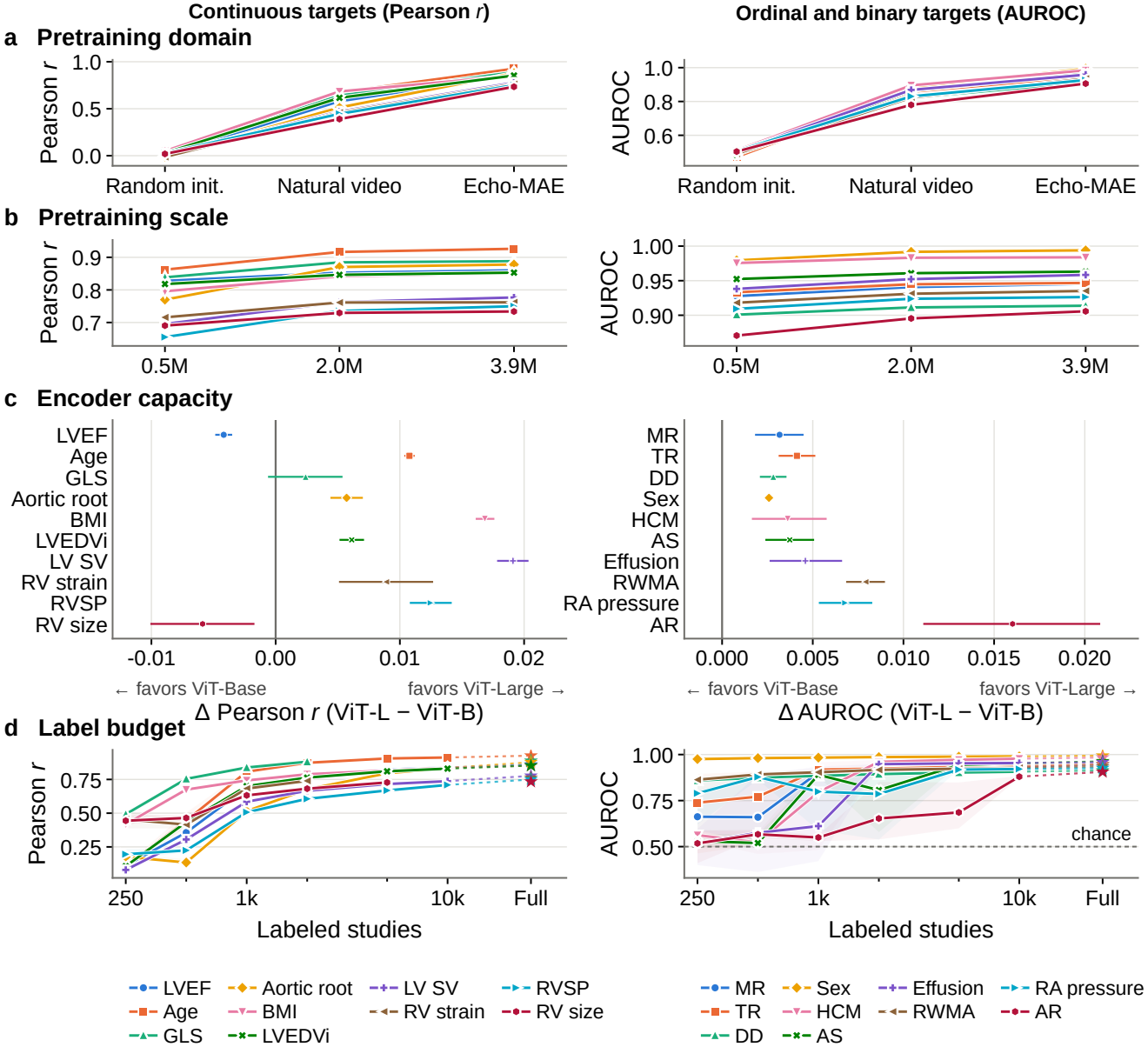
Embedding quality under a fixed frozen-probe protocol. (a) Random initialization, natural-video and echocardiography pretraining. (b) Pretraining scale: 493,909, 2,000,024 and 3,948,692 clips. (c) ViT-Large minus ViT-Base differences with paired 95% bootstrap intervals. (d) Heads retrained on 250–10,000 labeled studies; bands show minimum–maximum across three repeats; stars indicate all available labels. Ordinal AUROC thresholds: ≥moderate regurgitation; ≥grade 2 diastolic dysfunction. Abbreviations are defined in Appendix B.

#### Pretraining domain

Under the fixed frozen-probe protocol (Figure 6a), we compared randomly initialized (negative control), natural-video-pretrained and echo-pretrained encoders. Natural-video pretraining improved all 20 targets; continued echocardiographic self-supervision significantly improved each further. LVEF correlations were 0.0006, 0.580 and 0.860, respectively. Relative to natural-video pretraining, aortic root diameter (Δ*r* = +0.365) and right ventricular size (Δ*r* = +0.344) showed the largest correlation gains.

#### Pretraining scale

Models pretrained on 0.5, 2.0 and 3.9 million clips shared the architecture, objective, optimization procedure and frozen-probe evaluation protocol (Figure 6b). Increasing the pretraining set from 0.5 to 2.0 million clips significantly improved performance on all 20 targets, including correlation gains of +0.100 for aortic root diameter and +0.080 for right ventricular systolic pressure. Increasing the set further to 3.9 million clips significantly improved 18 of 20 targets, with generally smaller incremental gains. Differences for hypertrophic cardiomyopathy and right ventricular free-wall strain were unresolved. These three pretraining scales indicate a trend within the tested range, not a formal scaling law.

#### Encoder capacity

Using the same 3.9 million pretraining clips, ViT-Large (303M parameters) achieved higher point estimates than ViT-Base (85M parameters) on 18 of 20 targets, with 17 significant improvements and one unresolved difference (Figure 6c). ViT-Base performed significantly better on LVEF (Δ*r* = −0.0042; 95% CI, −0.005 to −0.004) and right ventricular size (Δ*r* = −0.0059; 95% CI, −0.010 to −0.002), with differences expressed as ViT-Large minus ViT-Base. We retained ViT-Base for subsequent analyses because ViT-Large offered only modest, task-dependent gains despite having approximately 3.5 times as many parameters.

#### Label budget

Across all 20 targets, heads were retrained on subsets of 250–10,000 labeled studies where available, with three repeats per budget and a fixed test cohort (Figure 6d). Label requirements varied across targets. Regional wall-motion abnormality, diastolic dysfunction and sex approached full-cohort performance with 250–1,000 studies, whereas LVEF reached *r* = 0.689 at 1,000 studies compared with 0.860 using all available training labels. Rare findings, including aortic stenosis, hypertrophic cardiomyopathy, pericardial effusion and aortic regurgitation, performed near chance at 250–500 studies and varied substantially across repeats. For mitral regurgitation, mean AUROC across three repeats at ≥ moderate severity was 0.903 with 1,000 training studies versus 0.946 with all 63,669. Mean four-grade quadratic-weighted *κ* remained below the full-label reference: 0.130 with 1,000 studies and 0.367 with 10,000 versus 0.471 with all labels. Available training labels were limited to 2,677 studies for GLS, 3,523 for RV free-wall strain and 6,113 for RV size; their fixed-budget curves therefore ended at the largest feasible budget.

## 5. Discussion

The principal finding is that a single frozen representation of B-mode echocardiography can support diverse cardiac prediction tasks through lightweight, task-specific supervision. The representation supported measurements, severity categories, and diagnostic findings, as well as patient-characteristic targets used to assess the breadth of retained information. The practical contribution of the work is the reuse of an encoder across heterogeneous tasks. Echocardiographic AI has largely been built by deciding first what the model should predict and then training it for that task. Our findings support a different paradigm: learn the cardiac representation first, and define the clinical task afterward.

The input restriction is important when interpreting the clinical targets. Valvular severity, diastolic dysfunction, and pressure-related findings were predicted from B-mode clips, although their reference labels were obtained from comprehensive integration of B-mode, M-mode, color and spectral Doppler.

Two comparisons place these findings in context. Against S3D trained on the probe-training cohort and its labels, a representation learned without clinical labels and read out through lightweight heads exceeded end-to-end supervision on most targets, with the largest margins for continuous measurements. Against external encoders, the advantage persisted when every encoder received new heads trained on the same external data, so it was not confined to training and evaluation at Mayo Clinic. Neither comparison establishes that masked-video reconstruction is a superior pretraining objective: the encoders differ in architecture, pretraining data, objective and input protocol and were read out by a common mean-pooled probe rather than their native systems, and S3D additionally averaged predictions over several temporal windows per clip, whereas Echo-MAE used a single window.

In the institutional comparisons, both against external encoders and against S3D (Figure 9 and Figure 7), differences were generally larger for continuous measurements than for categorical findings. One possible explanation is that masked-video reconstruction preserves detailed spatial and temporal information useful for recovering quantitative measurements, whereas categorical prediction may require less precise recovery of magnitude once clinically relevant distinctions are represented. Another is a ceiling effect: with AUROC values near 1.0, there is little room for differences between models to appear. These remain interpretations rather than demonstrated mechanisms, and so we treat the continuous-categorical difference as a qualitative pattern and do not compare effect sizes across MAE and AUROC. Nevertheless, the pattern suggests that the greatest value of a general-purpose echocardiographic representation may lie not in recognizing predefined disease categories, but in preserving the continuous structure and function of the heart from which those categories are ultimately derived.

**Figure 7:**
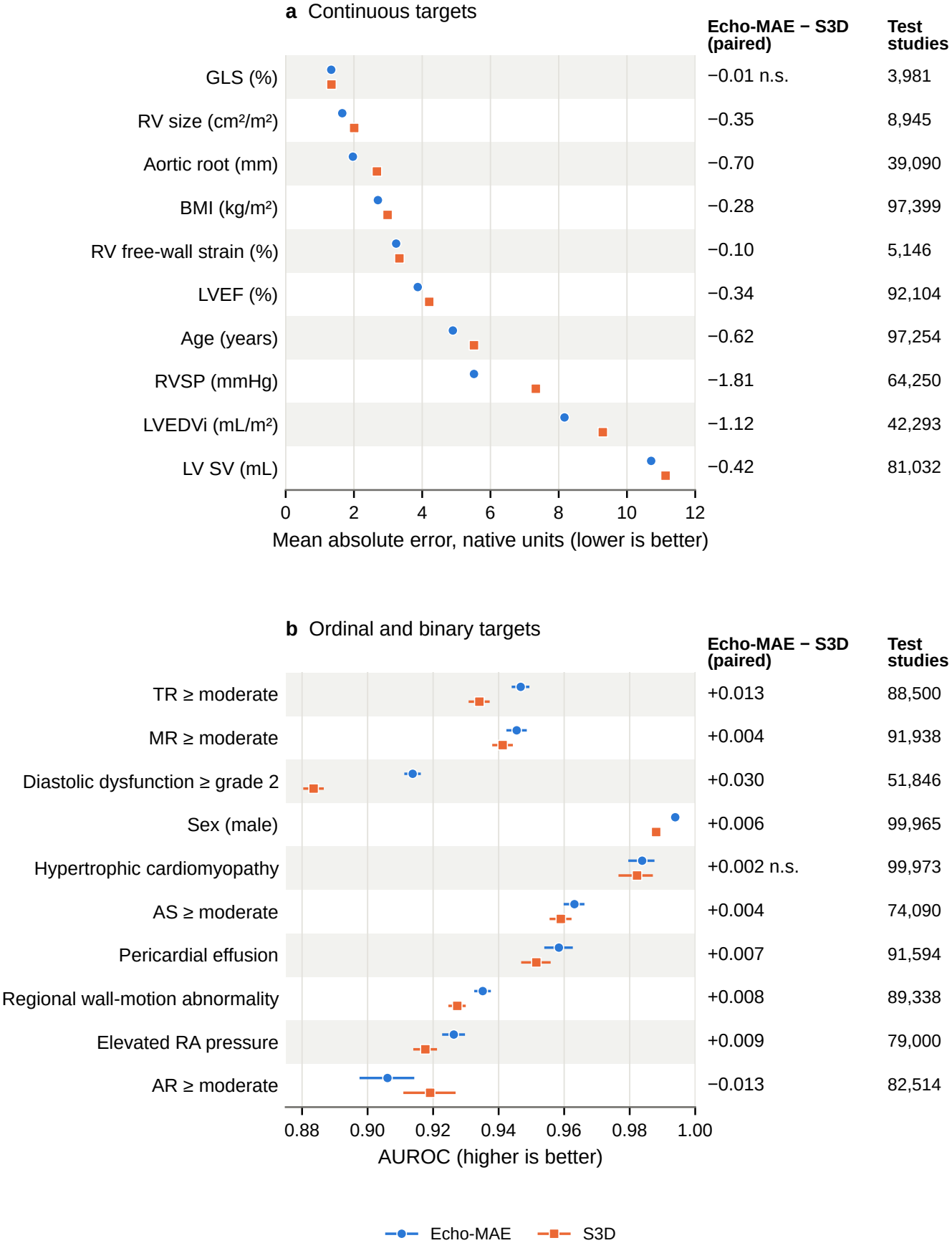
Echo-MAE compared with an end-to-end supervised multitask model. Echo-MAE with lightweight task-specific heads versus a 20-head S3D model trained end to end on the probe-training cohort and its labels, on the test studies shared by both models for each target (3,981 to 99,973). (a) Ten continuous targets by MAE in native units. (b) Three ordinal targets at their clinical threshold and seven binary targets by AUROC. Bars, marginal 95% bootstrap intervals. Right-hand column: paired difference Echo-MAE minus S3D (negative MAE and positive AUROC favour Echo-MAE) from 10,000 paired study resamples; n.s., paired interval includes zero.

The label-budget experiments showed that the supervision needed to read out the same frozen representation depends on prevalence and prediction granularity: diastolic dysfunction required relatively few labeled studies, whereas rare binary findings remained unstable at small budgets because few positive examples were available. For mitral and tricuspid regurgitation, binary discrimination also required fewer labels than ordinal severity grading. A reusable frozen representation can therefore reduce repeated encoder training, although the labeled data needed for an effective head remain phenotype-dependent. More broadly, a representation that encodes multiple dimensions of cardiac structure and function could serve as more than an intermediate feature space for individual prediction heads. Such embeddings may provide a compact representation of the cardiac phenotype that can be followed longitudinally, incorporated into patient-level representations, or combined with representations learned from ECGs, imaging, clinical records, and other modalities. In this setting, the echocardiographic foundation model becomes not only a reusable predictor, but a potential building block for multimodal models of the patient.

External transfer showed a consistent distinction between discrimination and calibration. Ejection-fraction correlation and discrimination were retained across all three external cohorts, whereas mean calibration shifted between settings, and range compression already present internally persisted externally. Strong external discrimination therefore does not guarantee accurate absolute predictions or an appropriate operating threshold at a new site. Local validation, and potentially recalibration or threshold adjustment, would therefore remain necessary before clinical deployment.

## 6. Limitations

Several limitations bound these results. Model development remained within a single integrated health system, and about 80% of patients in every cohort identify as non-Hispanic white, so performance in more racially and ethnically diverse populations remains incompletely characterized. The standardized frozen-probe comparison was designed to isolate representation quality and does not compare the maximum attainable performance of each model or its native inference system. Fine-tuning or model-specific readout strategies could yield different absolute performance and relative rankings. Several targets had low prevalence, although the large internal test cohort contained substantial absolute numbers of positive studies (845 for hypertrophic cardiomyopathy, 1,171 for aortic regurgitation, and 2,369 for pericardial effusion). Their low prevalence nevertheless limited the number of positive examples available at smaller label budgets. Strain measures were available in smaller labeled cohorts, limiting evaluation of their label-scaling behavior. Further limitations are discussed in Appendix C.

## 7. Conclusion

Large-scale self-supervised learning produced a reusable representation of B-mode echocardiography that supported measurements, disease severity, hemodynamics, myocardial mechanics, and patient characteristics through lightweight task-specific supervision, and remained informative across external datasets. This creates the possibility of treating the echocardiographic embedding itself as a reusable digital representation of the cardiac phenotype, one that can be interrogated for new clinical tasks, followed over time, and ultimately integrated with representations from ECG, other imaging, clinical records, and molecular data. In this paradigm, the output of echocardiographic AI is no longer only a measurement or diagnosis, but a general representation of the heart that can become a component of broader models of the patient.

## Data Availability

The Mayo Clinic data are not publicly available because they are electronic health records. Sharing these data externally without additional consent might compromise patient privacy and would violate the Institutional Review Board approval of the study. If other investigators are interested in performing additional analyses, requests can be made to the corresponding authors, Zachi I. Attia and Garvan C. Kane, and analyses could be performed in collaboration with the Mayo Clinic. EchoNet-Dynamic and EchoNet-Pediatric (Stanford University), and MIMIC-IV-ECHO and MIMIC-IV (PhysioNet, credentialed access), are available from their respective providers under their data-use agreements.

https://physionet.org/content/mimic-iv-echo/1.0/

https://physionet.org/content/mimiciv/3.1/

https://echonet.github.io/dynamic/

https://echonet.github.io/pediatric/

## Acknowledgments

This work was supported by the MC-AIR Awards from Mayo Clinic Advanced Innovation Research. The content is solely the responsibility of the authors and does not necessarily represent the official views of Mayo Clinic.

## Appendix A. Supplementary methods

### A.1. Study design

This was a retrospective study of transthoracic echocardiograms acquired during routine clinical care at Mayo Clinic campuses in Rochester, Minnesota; Jacksonville, Florida; and Arizona, and at community practices of the Mayo Clinic Health System, between 2000 and 2026. The site composition is matched across the self-supervised pretraining, probe-validation, and test cohorts (Table 1). The study was approved by the Mayo Clinic Institutional Review Board.

Three external datasets were used for out-of-distribution validation, none of which contributed to model development: EchoNet-Dynamic, EchoNet-Pediatric (Stanford University) and MIMIC-IV-ECHO v1.0 (Beth Israel Deaconess Medical Center) (Ouyang et al., 2020; Reddy et al., 2023; Gow et al., 2026; Goldberger et al., 2000). No data from these external datasets were used to train, tune, or otherwise develop the institutional encoder or task-specific prediction heads. These datasets are publicly released and used under their respective data-use agreements.

### A.2. Cohort construction

Cohorts were assigned at the patient level so that each patient belonged to only one cohort. A predefined subset of patients formed the internal test cohort. From the remaining development pool, patients were selected for self-supervised pretraining using a fixed randomization procedure, with the three pretraining-scale cohorts drawn from the same patient ordering. The remaining eligible patients formed the probe cohort, which was divided into probe-training and probe-validation cohorts. The pretraining, probe-training, probe-validation and internal test cohorts were therefore patient-disjoint by construction.

Two sets of exclusions were applied. First, at the clip level, only acquisitions with B-mode as the primary imaging mode were retained. Acquisitions using color flow Doppler, color M-mode, M-mode, pulsed-wave spectral Doppler or continuous-wave spectral Doppler were excluded. An automated view classifier (Naser et al., 2024) assigned each clip to one of eight standard views or to ‘other’ category. The eight standard views were A2C, A3C, general A4C, right-ventricle-focused A4C, PLAX of the left ventricle, PLAX with a zoomed aortic valve, PSAX with a zoomed aortic valve, and PSAX with a non-zoomed aortic valve. The probe-training, probe-validation, internal test, and external evaluation cohorts were restricted to these eight standard views. The self-supervised pretraining cohort was not restricted by view; all eligible B-mode clips were retained so that pretraining included the broader range of acquired cardiac anatomy.

Second, studies from patients who had undergone a cardiac intervention that could affect structural measurements were excluded from all label-using cohorts. These interventions included heart transplantation, aortic-valve prosthesis including transcatheter aortic valve replacement, mitral-valve intervention including transcatheter mitral-valve replacement or repair, tricuspid-valve intervention and left ventricular assist device implantation.

### A.3. Downstream targets and reference labels

The study evaluated 20 task specific benchmarks comprising 10 continuous, 3 ordinal and 7 binary outcomes. Reference labels were obtained from structured measurements, severity grades, and coded diagnostic fields in the clinical echocardiography reporting system. Continuous targets were restricted to physiologically plausible ranges specified in Table 2 before model training. Values outside these ranges were set to missing, and studies with a missing reference label for a given target were excluded from that task only. Training, validation, and test study counts for each target are given in Table 9.Target-specific view requirements were fixed before probe training and applied consistently during probe training and evaluation.

**Table 9:** Number of studies per target in the probe-training, probe-validation and internal test cohorts. A study is counted if it has a reference label for the target and at least one clip in the target’s eligible views; each study is one patient.

| Target | Training studies | Validation studies | Test studies |
|---|---|---|---|
| *Continuous targets* |  |  |  |
| LV ejection fraction (%) | 63,958 | 21,451 | 92,104 |
| Age (years) | 68,087 | 22,830 | 97,254 |
| Global longitudinal strain (%) | 2,677 | 914 | 3,981 |
| Aortic root diameter (mm) | 27,155 | 9,112 | 39,461 |
| Body-mass index (kg/m<sup>2</sup>) | 68,050 | 22,822 | 97,399 |
| LV end-diastolic volume index (mL/m<sup>2</sup>) | 28,910 | 9,754 | 42,293 |
| LV stroke volume (mL) | 55,731 | 18,735 | 81,032 |
| RV free-wall strain (%) | 3,523 | 1,205 | 5,146 |
| RV systolic pressure (mmHg) | 44,926 | 15,033 | 64,250 |
| RV size (cm<sup>2</sup>/m<sup>2</sup>) | 6,113 | 2,093 | 8,945 |
| *Ordinal targets* |  |  |  |
| Mitral regurgitation, at least moderate | 63,669 | 21,400 | 91,938 |
| Tricuspid regurgitation, at least moderate | 62,195 | 20,924 | 88,500 |
| Diastolic dysfunction, grade 2 or greater | 35,853 | 12,083 | 51,846 |
| *Binary targets* |  |  |  |
| Sex (male) | 70,058 | 23,521 | 99,965 |
| Hypertrophic cardiomyopathy | 70,060 | 23,522 | 99,973 |
| Aortic stenosis, at least moderate | 52,038 | 17,518 | 74,262 |
| Pericardial effusion | 63,487 | 21,275 | 91,594 |
| Regional wall-motion abnormality | 62,668 | 20,980 | 89,338 |
| Elevated RA pressure | 55,196 | 18,611 | 79,000 |
| Aortic regurgitation, at least moderate | 57,508 | 19,402 | 82,703 |

The ordinal targets were mitral regurgitation, tricuspid regurgitation, and diastolic dysfunction. Mitral and tricuspid regurgitation were derived from structured maximum-severity fields and mapped from the original seven-grade reporting scale to the four ordered categories: at most mild–moderate, moderate, moderate–severe and severe. The lowest category therefore combined all reported grades below moderate severity. Diastolic dysfunction was represented on a four-grade scale from 0 (normal) to 3 (grade III) as described in the latest guidelines rather than using the labels recorded in the original clinical echo reports (Nagueh et al., 2025). Cumulative ROC curves and confusion matrices for mitral and tricuspid regurgitation are shown in Figure 8.

**Figure 8:**
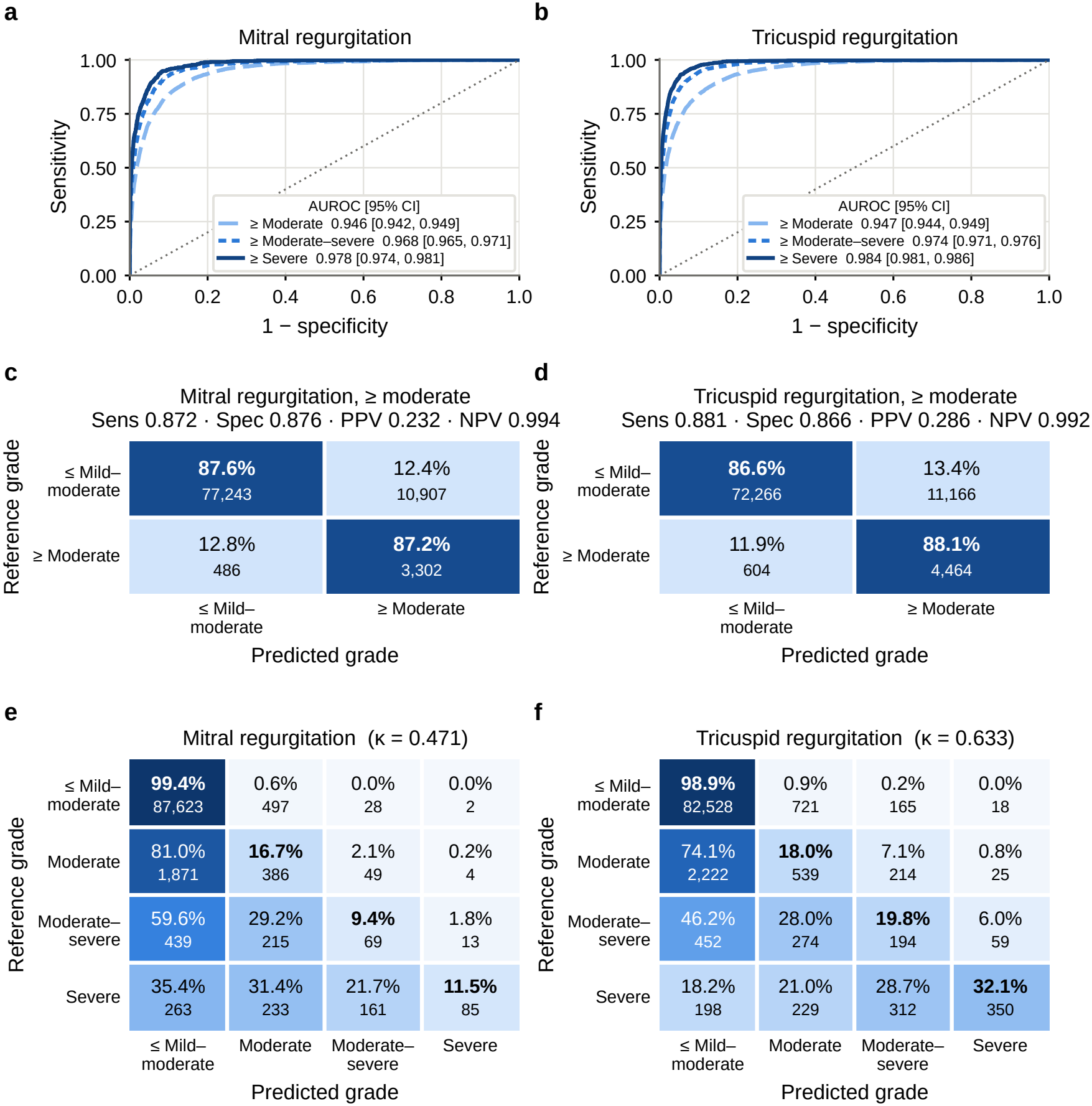
Mitral and tricuspid regurgitation on the internal test cohort (Echo-MAE, ViT-Base, 3.9M pretraining clips, MLP heads). (a, b) Cumulative ROC curves at the at-least-moderate, at-least-moderate–severe and severe thresholds, with AUROC and 95% bootstrap intervals. (c, d) Binary confusion matrices for at-least-moderate regurgitation at the operating point selected on the probe-validation cohort, with sensitivity, specificity and positive and negative predictive values. (e, f) Four-grade confusion matrices, with study-level predictions rounded to the nearest grade as for quadratic-weighted *κ*. In all matrices, rows are reference grades and columns predicted grades; each cell gives the row percentage and the number of studies.

The seven binary targets were sex, hypertrophic cardiomyopathy, aortic stenosis of at least moderate severity, aortic regurgitation of at least moderate severity, pericardial effusion, regional wall-motion abnormality and elevated right atrial pressure. Hypertrophic cardiomyopathy was defined by a definite coded diagnostic impression. Pericardial effusion was considered positive when the coded severity was at least small. Elevated right atrial pressure was defined by a reported right atrial pressure category of 15 or 20 mmHg. Aortic stenosis was considered positive at a final structured severity grade of at least moderate. Regional wall-motion abnormality was defined by a wall-motion score index of at least 1.1.

Continuous and ordinal targets were additionally evaluated at clinically relevant binary thresholds where applicable. Reduced left ventricular ejection fraction was defined as less than 40%, elevated right ventricular systolic pressure as at least 40 mmHg, mitral and tricuspid regurgitation as at least moderate severity, and diastolic dysfunction as grade 2 or greater.

Eligible views were A2C, A3C, general A4C and PLAX of the left ventricle for LVEF, LV end-diastolic volume index, LV stroke volume, GLS, mitral regurgitation, hypertrophic cardiomyopathy, regional wall-motion abnormality, age, sex and body mass index; general A4C and right-ventricle-focused A4C for RV free-wall strain, RV size, RV systolic pressure, tricuspid regurgitation and right atrial pressure; the four left ventricular views listed above plus right-ventricle-focused A4C for diastolic dysfunction and pericardial effusion; A3C, PLAX of the left ventricle and PLAX with a zoomed aortic valve for aortic stenosis and aortic regurgitation; and both PLAX views for aortic root diameter.

### A.4. Video preprocessing

Echocardiogram clips were processed together for all the institutions used by all experiments. The imaging sector was identified for all DICOM clips and cropped, which removed the ECG strip, text, and the vendor logo. The luminance was extracted from the color-encoded pixel data. The color-flow Doppler clips were discarded using metadata tags and manual pixel-based analysis. The resulting clip was resized to 256 × 256 and stored as a single channel with acquisition metadata. Each clip was assigned to a view label by an automated view classifier limited to eight B-mode views.

Dataset-level pixel statistics were computed with Welford’s online algorithm over a random sample of the pretraining cohort (Welford, 1962). Mean and standard deviation on the [0, 1] scale, from 5,000 clips (24.2 × 10^9^ pixels), stable to ±0.0004 beyond 2,000 clips. The same constants are used for self-supervised pretraining and for all downstream feature extraction.

### A.5. Self-supervised pretraining

#### A.5.1. ARCHITECTURE

The encoder is a VideoMAE v2 vision transformer (Dosovitskiy et al., 2021). The model is ViT-Base of patch size 16, tubelet size 2, embedding dimension 768, 12 layers, 12 heads. The inputs are 24 frames at 256 × 256. This gives 12 × 16 × 16 = 3,072 tokens. The asymmetric decoder used during pretraining (He et al., 2022; Tong et al., 2022) has embedding dimension 384, 4 layers and 6 heads, and predicts 512 values per token (16 × 16 × 1 × 2 = one single-channel tubelet). The model-size comparison uses ViT-Large (dimension 1024, 24 layers, 16 heads) with a 512-dimensional, 4-layer, 8-head decoder. The patch-embedding projection was adapted from three-channel to one-channel input by summing the pretrained RGB kernels along the channel axis. Encoders were warm-started from natural-video-pretrained VideoMAE v2 weights (Wang et al., 2023), obtained by masked-autoencoder pretraining on unlabeled natural video followed by action-recognition fine-tuning, and were adapted to echo by continued masked-autoencoding. Only the encoder weights were loaded; the action-classification head was discarded.

#### A.5.2. SAMPLING AND AUGMENTATION

For each training sample, a 48-frame continuous window was selected at a random start position and decimated at stride 2 to give 24 frames. Augmentation parameters were sampled once per clip rather than per frame, so all frames of a sample share the same transform: multi-scale random crop, horizontal flip, brightness and contrast jitter, and Gaussian blur, with 40% of clips bypassing augmentation entirely. Frames were then normalized by the dataset statistics. Tube masking was applied at a ratio of 0.9 (Tong et al., 2022), with one spatial mask pattern drawn per sample and repeated across all temporal positions.

#### A.5.3. OPTIMIZATION

Pretraining used AdamW with weight decay 0.05, gradient-norm clipping at 3.0, stochastic depth 0.1, 100 epochs, and a cosine learning-rate schedule with 10 warm-up epochs. Distributed data-parallel training was used for self-supervised pretraining. ViT-Base runs used 8 GPUs on a single node with a per-GPU batch size of 24, whereas the ViT-Large 3.9M experiment used 16 GPUs across two nodes with a per-GPU batch size of 12. Both therefore used an effective global batch size of 192. The base learning rate of 1.5 × 10*^−^*^4^ and minimum learning rate of 1 × 10*^−^*^6^ were scaled to the effective batch size (× 192/256), yielding 1.125 × 10*^−^*^4^ and 7.5 × 10*^−^*^7^ for both models.

#### A.5.4. VALIDATION AND CHECKPOINT SELECTION

A patient-level holdout from the pretraining pool (11,504 patients after exclusions, one study per patient, 393,763 clips) had no patient overlap with any pretraining, probe-training, probe-validation, or internal test cohort. It was used only to select the checkpoint with the lowest masked-reconstruction loss, not for downstream training, operating-point selection, or reported performance estimates. For all four pretrained encoder configurations, the selected checkpoint came from one of the final two epochs of the 100-epoch training schedule.

### A.6. Frozen-feature extraction and downstream probing

The pretrained encoder was frozen for all downstream analyses. At feature extraction, a single temporal input was constructed for each clip. For clips shorter than the required temporal sampling window, the final frame was repeated as needed to complete the model input. This padding procedure was used wherever short clips were retained during model development and external evaluation. The institutional test cohort contained only clips with at least 48 frames, and MIMIC-IV-ECHO was restricted to the same minimum clip length. Encoder output tokens were mean-pooled over all temporal and spatial positions to obtain a single 768-dimensional vector per clip. Mean pooling was used for the main analyses and for comparisons with external echocardiographic foundation and supervised models to standardize the downstream representation-extraction procedure.

A two-layer perceptron head was trained for each task on the frozen features. The head mapped the 768-dimensional clip representation to a 256-dimensional hidden layer with ReLU activation and dropout of 0.3, followed by the task-specific output layer, corresponding to approximately 197,000 parameters for a scalar target. For ordinal targets, the head emitted K − 1 threshold logits and was trained and decoded using the CORN rank-consistent ordinal formulation (Shi et al., 2023). Binary targets used a two-logit softmax output, and continuous targets used a scalar output.

Probes were trained using AdamW with a learning rate of 1 × 10−^3^, weight decay of 1 × 10−^4^, a batch size of 4,096 and 100 epochs, with a cosine learning-rate schedule decaying to 1 × 10−^6^. Continuous targets used mean squared error loss, binary targets used weighted cross-entropy, and ordinal targets used the unweighted CORN conditional-likelihood loss. For each task, the reported probe corresponded to the epoch with the best performance on the probe-validation cohort.

The same frozen-feature probing framework was used across encoder comparisons, with the downstream head architecture, loss functions and data splits held fixed. The evaluated encoders included our echocardiography-pretrained ViT-Base at three pretraining-data scales, ViT-Large at the largest pretraining scale, a natural-video-initialized ViT-Base without echocardiographic pretraining, a randomly initialized ViT-Base, two external foundation models, EchoPrime and EchoJEPA, and one external supervised multitask model, PanEcho. The random-to-natural-video-to-echocardiography comparison therefore evaluated a controlled progression of pretraining, while the pretraining-scale and encoder-capacity experiments varied those factors under the same downstream probing framework.

Predictions were generated per clip and aggregated to the study level. Continuous predictions were averaged across clips, whereas classification predictions were aggregated by averaging the per-class probability vectors before deriving the study-level prediction.

### A.7. Comparison with pretrained encoders and the supervised reference

#### A.7.1. ENCODER IMPLEMENTATIONS

EchoPrime (Vukadinovic et al., 2026) was reproduced as a frozen encoder using an MViT-v2-S backbone (Li et al., 2022) with the published 512-dimensional projection head and released encoder weights. Each frame was cropped to preserve aspect ratio, zoom-cropped by 10% and resized to 224 × 224 by cubic interpolation, with grayscale frames repeated across three channels and normalized per channel using the published constants on the 0–255 scale. Sixteen frames were sampled from a 32-frame span at stride 2. The model returned one 512-dimensional representation per clip.

EchoJEPA was evaluated using its published ViT-Large echocardiography checkpoint (Munim et al., 2026), with the EMA target encoder and repository evaluation preprocessing: 16 frames at a frame step of 2, grayscale replicated across three channels, short-side resize to 256, center crop to 224, and ImageNet normalization. Patch tokens were mean-pooled to a single 1,024-dimensional representation per clip. EchoJEPA’s native feature extractor uses an attentive pooler; this was replaced with mean pooling to standardize representation readout across encoders.

PanEcho was evaluated as a frozen encoder using its released v1.0 weights (Holste et al., 2025) and native architecture: a per-frame ConvNeXt-Tiny image encoder (Liu et al., 2022) followed by a four-layer, eight-head temporal transformer with mean pooling. The model was used in backbone-only mode, yielding the 768-dimensional pooled representation supplied to PanEcho’s original task-specific heads. For each encoder, separately trained probes used the common architecture and training procedure described in Methods, and clip-level predictions were aggregated to the study level using the same procedure.

#### A.7.2. DATASET-SPECIFIC SUPERVISION ON EXTERNAL COHORTS

For the main encoder comparison (Figure 4), each encoder was frozen, and a new probe was trained for each target using the development data of the external dataset itself. Probes used the institutional architecture and training procedure: a two-layer perceptron with 256 hidden units and dropout of 0.3; CORN for ordinal targets; positive-class weighting capped at 50 for binary targets; mean squared error for continuous targets; and AdamW with a learning rate of 1 × 10−^3^ and weight decay of 1 × 10−^4^. Models were trained for 100 epochs with cosine learning-rate decay to 1 × 10−^6^, and the best epoch was selected on the validation split using study-level Pearson correlation for continuous targets and quadratic-weighted *κ* for binary and ordinal targets. Batch size was fixed at 256 for all encoders because the external training sets were substantially smaller than the institutional cohort. Only the input feature dimension differed between encoders, and the same random seed was used across encoder arms.

EchoNet-Pediatric apical four-chamber studies (3,176 studies from 1,598 patients) were evaluated using the dataset’s ten patient-disjoint folds (Reddy et al., 2023) in rotation, with fold k used for testing, fold k + 1 for validation and the remaining eight folds for training, such that every study was predicted exactly once out of fold. EchoNet-Dynamic used its official training, validation and test splits (Ouyang et al., 2020) of 7,465, 1,288 and 1,277 studies, respectively. Its released end-diastolic and end-systolic volumes were included as additional benchmark targets outside the 20-target institutional panel. Because the public release does not provide patient identifiers, patient-level separation of these splits could not be verified. MIMIC-IV-ECHO was split according to the last digit of the subject identifier: 0–5 for training, 6–7 for validation and 8–9 for testing, comprising 2,670, 907 and 915 patients, respectively, with no patient appearing in more than one split. Eight targets harmonized with the institutional definitions were evaluated.

For targets shared with the institutional analyses, the same label definitions, physiologic ranges and target-specific view requirements were used. All encoder arms were evaluated on identical test studies with identical reference values. No encoder was fine-tuned, no native downstream head was used, and no threshold selection or calibration was performed using test data.

#### A.7.3. INSTITUTIONAL PROBING

For the institutional comparison (Figure 9), probes with the same task-specific architecture were trained separately for each frozen encoder on the probe-training cohort and evaluated on the internal test cohort. The downstream probing procedure and study-level aggregation were held fixed across encoders, and operating points for threshold-based metrics were selected on the probe-validation cohort by maximizing Youden’s J.

**Figure 9:**
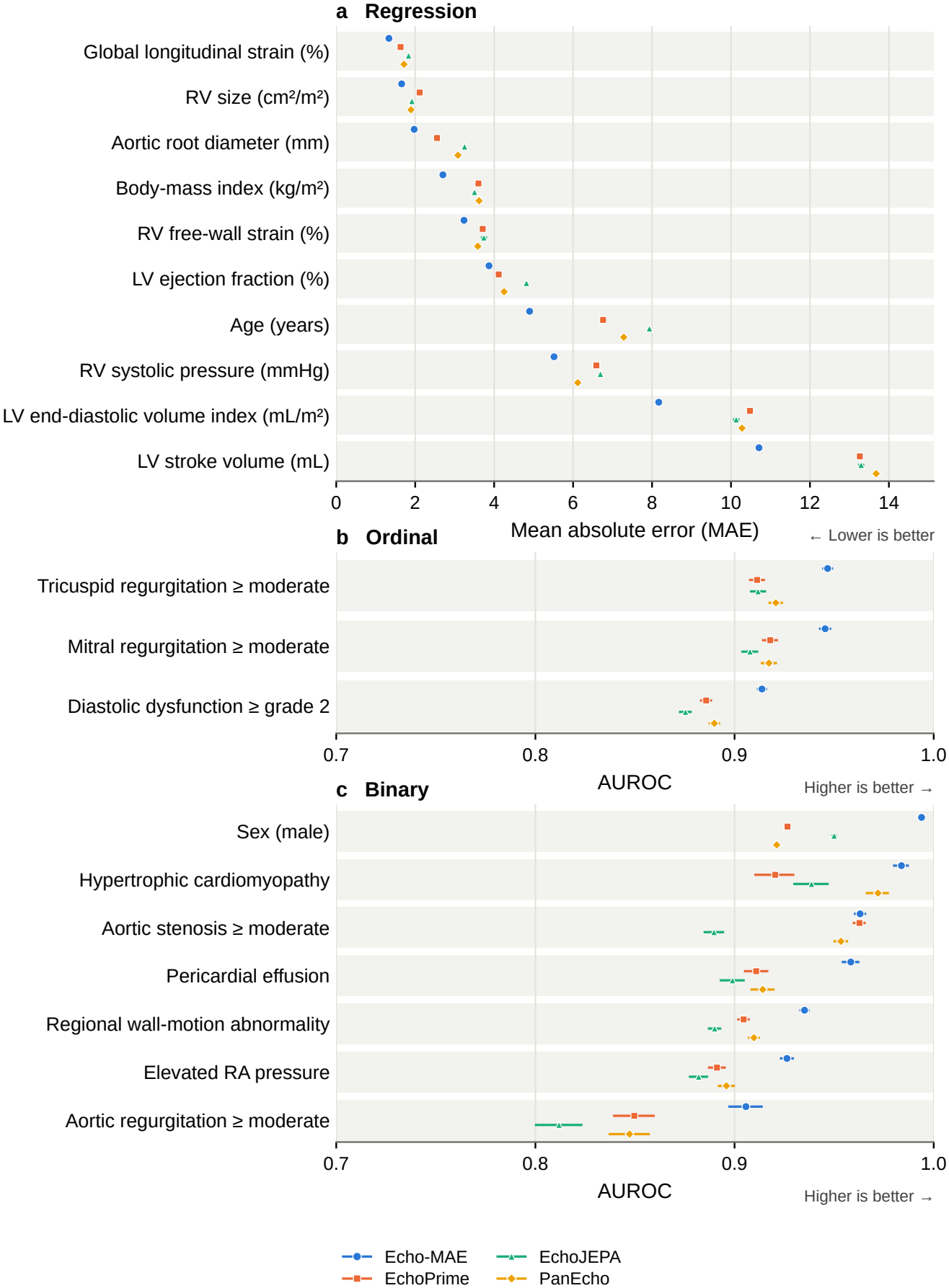
Frozen encoders under institutional probing: Echo-MAE, EchoPrime, EchoJEPA and PanEcho read out through identical heads trained and evaluated on the Mayo Clinic cohorts. Echo-MAE was pretrained on Mayo Clinic data and the others outside it. Paired differences (Pearson *r* for continuous targets, AUROC otherwise) favoured Echo-MAE on all 20 targets against PanEcho and EchoJEPA and on 19 against EchoPrime (aortic stenosis unresolved). (a) MAE; (b, c) AUROC; bars, marginal 95% bootstrap intervals.

#### A.7.4. SUPERVISED S3D REFERENCE

The internal supervised reference was a 20-head S3D model based on a published S3D framework (Anisuzzaman et al., 2026) and trained end to end from random initialization on institutional echocardiography data. The network used a one-channel S3D backbone (Xie et al., 2018) with global adaptive pooling to a 1,024-dimensional representation and 20 task-specific heads, comprising 7.92 million parameters in total. The shared backbone and all heads were trained jointly. Inputs comprised 24 frames sampled at stride 2 from 48-frame windows at 256 × 256 pixels, with intensities scaled to [0, 1] without mean and standard-deviation normalization.

The model was trained on the probe-training cohort and validated on the probe-validation cohort, with the same reference labels as the frozen-representation probes, and the checkpoint with the lowest validation loss was used. Neither its training nor validation cohort overlapped with the internal test cohort. At evaluation, predictions from temporal windows within each clip were averaged to obtain clip-level predictions, which were then re-aggregated to the study level by averaging across clips.

Comparisons were performed separately for each target on the exact intersection of studies for which both models produced a prediction, and a reference label was available, ranging from 3,981 to 99,973 studies. Between-model comparisons used paired bootstrap resampling of the same studies and were based on mean absolute error for continuous targets and AUROC for ordinal-threshold and binary targets; neither metric requires an operating point.

### A.8. External evaluation without site-specific retraining

The external evaluation of Echo-MAE (Figure 5) is zero-shot: the encoder, probe head and operating point fitted on the institutional data were transferred without refitting, recalibration or threshold re-selection. The encoder comparison in Figure 4 differs and uses dataset-specific probes (A.7.2).

#### A.8.1. ECHONET-DYNAMIC AND ECHONET-PEDIATRIC

All 10,030 clips of the public release were used as a single test set, ignoring the original train/validation/test partition. Clips are apical four-chamber only, 112 × 112, from a single institution. Frames are resized to 256, center-cropped, and normalized with the same constants as the institutional data. Mean absolute error, Pearson correlation, and AUROC are reported. For EchoNet-Pediatric, apical four-chamber clips only were used, comprising 3,284 videos from 3,176 studies in 1,598 patients, and were analyzed as a single test set. EchoNet-Dynamic and EchoNet-Pediatric were evaluated without a minimum clip-length exclusion; shorter clips were handled using the same terminal-frame padding procedure described above.

#### A.8.2. MIMIC-IV-ECHO v1.0

Labels were derived from the release’s structured-measurement tables and linked to imaging studies using procedure ID, equivalent to the MIMIC-IV-ECHO study ID, with each procedure representing one echocardiographic examination. Preprocessing yielded 170,748 B-mode clips from 7,096 studies; 88,821 clips from 7,072 studies were assigned to one of the eight eligible views. After requiring at least 48 frames and a linked label record, the final feature-extraction cohort comprised 84,747 clips from 6,980 studies in 4,492 patients. Features were successfully extracted for all eligible clips. Eight targets could be reliably harmonized with the internal definitions: age, sex, body mass index, left ventricular ejection fraction, mitral regurgitation grade, tricuspid regurgitation grade, left ventricular stroke volume and left ventricular end-diastolic volume index. Age and sex were obtained from the linked hospital tables (Johnson et al., 2023). Per-target analysis counts varied according to label and required-view availability.

### A.9. Statistical analysis

Continuous targets were summarized using Pearson correlation, coefficient of determination (R^2^), mean absolute error (MAE) and, for the dataset-specific comparison, root-mean-square error (RMSE). Ordinal targets were summarized using quadratic-weighted Cohen’s kappa (*κ*) and AUROC at each cumulative “at least grade k” threshold; confusion matrices, positive predictive value and negative predictive value are additionally reported for mitral and tricuspid regurgitation. Binary targets were summarized using the AUROC, sensitivity, and specificity. Operating points for threshold-based analyses were selected at the study level on the probe-validation cohort by maximizing Youden’s J statistic (Youden, 1950), defined as sensitivity + specificity - 1, and were applied unchanged to the internal test cohort and, where applicable, the external cohorts.

All confidence intervals were 95% percentile bootstrap intervals calculated from 10,000 study-level resamples using a fixed random seed. Between-model differences were assessed using paired bootstrap resampling of the same studies. For the dataset-specific comparison (Figure 4), resampling was clustered by patient for EchoNet-Pediatric and MIMIC-IV-ECHO, where patients contributed more than one study, and resampling by study for EchoNet-Dynamic, which provides no patient identifiers; EchoNet-Pediatric intervals were computed on the pooled out-of-fold predictions. A difference was considered statistically significant when its 95% confidence interval excluded zero; otherwise, the comparison was classified as unresolved. Confidence intervals were not adjusted for multiplicity.

### A.10. Computing hardware and software

Experiments ran on an on-premises SLURM cluster of nodes with 8 NVIDIA B200 GPUs (183 GB each), 224 CPU cores and approximately 2 TB of system memory per node. Self-supervised pretraining used distributed data parallelism on NVIDIA B200 GPUs. ViT-Base runs used one 8-GPU node, whereas the ViT-Large 3.9M experiment used two nodes (16 GPUs total). Feature extraction was sharded across 8 GPUs, and probe training used a single GPU.

Software: Python 3.11.15, PyTorch 2.10.0 (CUDA 12.8), NumPy 2.2.6, scikit-learn 1.8.0, SciPy 1.17.1, pandas 2.3.3.

## Appendix C. Additional limitations

The reference standard consists of retrospectively collected structured measurements and severity grades recorded by the interpreting cardiologist during routine clinical practice. It therefore reflects interobserver variability, which may affect measured agreement between model predictions and reference labels. Clips are assigned to one of eight views by an automated classifier, and each target-specific view gate is consequently subject to classification errors. The view gate for right atrial pressure additionally serves as a proxy because the inferior vena cava, which provides the primary evidence for that estimate, is not among the eight views. External validation covers a limited range of views, vendors and institutions. EchoNet-Dynamic includes only apical four-chamber views from a single vendor and institution. MIMIC-IV-ECHO reference labels came from its source institution’s structured measurements, with our thresholds applied, and its clips were assigned views by the automated classifier used for the internal cohorts.

## Appendix D. Supplementary tables and figures

## Appendix B. Abbreviations

AR/AS: aortic regurgitation/stenosis
AUROC: area under the receiver operating characteristic curve
BMI: body-mass index
DD: diastolic dysfunction
GLS: global longitudinal strain
HCM: hypertrophic cardiomyopathy
LV/RV: left/right ventricular
LVEDVi: LV end-diastolic volume index
LVEF: LV ejection fraction
LV SV: LV stroke volume
MR/TR: mitral/tricuspid regurgitation
RA: right atrial
RVSP: RV systolic pressure
RWMA: regional wall-motion abnormality
Effusion: pericardial effusion
ViT-B/ViT-L: ViT-Base/ViT-Large

